# Multiweek digital food logging and wearable activity resolve diet and exercise trade-offs across glucose, insulin, inflammation, and apolipoprotein B

**DOI:** 10.64898/2026.12.16.26370681

**Authors:** Paul Ginart, Michael Loesche

**Affiliations:** Precision Longevity Consultants, PLLC, Cambridge, MA, USA

**Keywords:** food substitution, dietary patterns, physical activity, apolipoprotein B, fasting insulin, continuous glucose monitoring, digital health, food logging, low-carbohydrate diet, Mediterranean diet

## Abstract

**Background:** Cardiometabolic risk spans multiple biological domains, including glycemia, insulin resistance, inflammation, and apolipoprotein B (ApoB), so short recalls, single scores, and isolated sensors like continuous glucose monitoring (CGM) can hide opposing trade-offs. Multiweek AI-assisted food logs with wearables, CGM, and blood panels can evaluate these domains concurrently.

**Objective:** To determine how food substitutions, diet scores, and movement align across these domains on one standardized scale.

**Methods:** In 2,641 nondiabetic US adults (median 39 logged days; median 71% AI-assisted calories), foods were grouped as whole plant, animal, or refined/processed. Equal-calorie substitution models estimated cross-sectional differences across 8 biomarkers organized into 4 axes per SD (∼250 kcal/d or ∼3,155 steps/d), adjusted for movement and covariates, alongside 12 diet scores and repeat draws.

**Results:** Due to day-to-day intake variability, 6–11 logged days were predicted to recover 80% of habitual signal versus half from 2 days. Per SD, replacing refined with whole plant foods aligned favorably across all axes, tracking 13.8% lower insulin, 23.2% lower hsCRP, 2.8% lower CGM glucose, and 1.8% lower ApoB, whereas animal foods tracked 2.0% lower CGM glucose and flat HbA1c alongside 5.0% higher ApoB. Although whole grains, fruit, and refined grains all raised post-meal glucose, only refined grains tracked higher fasting insulin. Across 12 diet scores, this plant-versus-animal split separated the healthy low-carbohydrate score, mirroring Mediterranean at 2.3% lower ApoB, from the animal-based low-carbohydrate score at 4.9% higher ApoB. Diet and movement aligned with distinct axes: diet tracked ApoB, steps tracked 9.0% lower insulin and 13.0% lower hsCRP despite flat glucose, and strength or vigorous cardio tracked lower glucose. On repeat blood draws, within-person shifts matched direction for all 19 cross-sectionally significant associations, with 6 reaching P < 0.05.

**Conclusions:** Multiweek digital phenotyping reveals trade-offs single sensors miss, showing diet and exercise align with complementary pathways.

**Summary Box:** *What is already known on this topic:*

- Short 1- to 2-day dietary recalls substantially dilute habitual diet–biomarker associations through day-to-day eating noise, while clinicians and consumers increasingly judge diets from continuous glucose monitoring (CGM) alone.
- Habitual diet, 24-hour CGM, wearable activity and blood panels have rarely been evaluated together on one standardized scale in free-living adults.

*What this study adds:*

- Across 125,700 logged days in 2,641 nondiabetic US adults, 6 to 11 days of AI-assisted food logging were predicted to recover 80% of habitual diet signal, versus roughly half from 2 days.
- Glucose-only tracking misses two splits: whole grains, fruit and refined grains all raise post-meal glucose yet only refined grains track higher fasting insulin, whereas animal-based low-carbohydrate diets track lower 24-hour CGM glucose alongside 4.9% higher apolipoprotein B (ApoB) per SD, unlike the healthy low-carbohydrate and Mediterranean scores.
- Diet and movement align with distinct pathways: diet uniquely explains over 6 times more lipoprotein variance than activity, daily steps track lower insulin and hsCRP despite flat CGM, and strength or vigorous cardio tracks lower 24-hour glucose, with repeat draws concordant across all 19 significant pairs.

*How this study might affect research, practice or policy:*

- Supports 1 to 2 weeks of AI-assisted logging as a scalable digital phenotyping tool for precision nutrition research, and shows why evaluating CGM alongside ApoB and fasting insulin captures cardiometabolic trade-offs missed by glucose monitoring alone.

**Graphical abstract:** 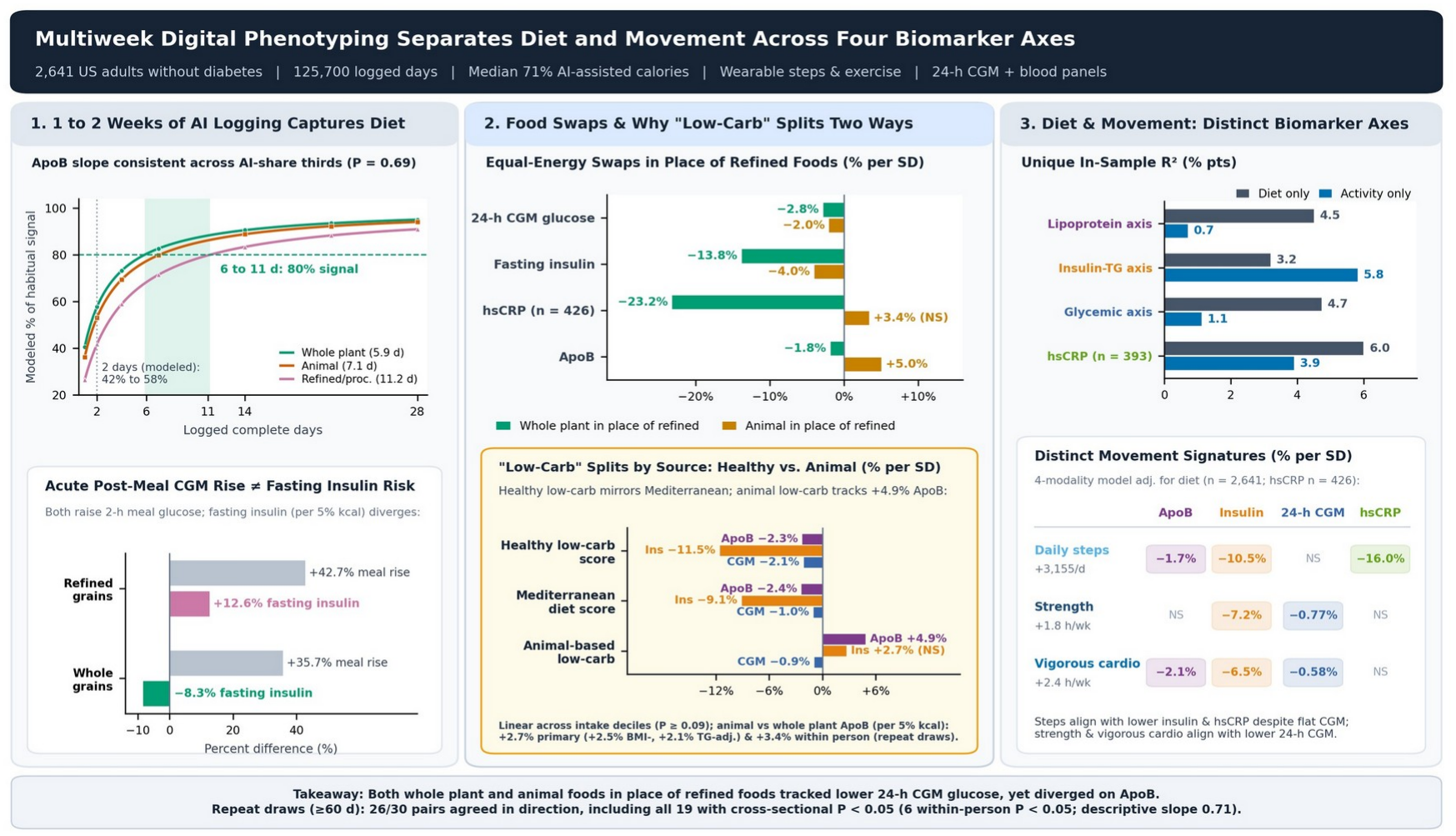

Multiweek digital phenotyping separates food substitutions, plant-forward versus animal-based low-carbohydrate patterns, daily walking and structured exercise across 4 cardiometabolic biomarker axes (n = 2,641 US adults without diabetes).

## Introduction

Cardiometabolic health spans multiple dimensions. Here we organize cardiometabolic risk into 4 clinically tracked biomarker domains: apolipoprotein B (ApoB)–containing lipoproteins, which drive atherogenesis;^1,2^ insulin resistance and dyslipidemia, reflected in fasting insulin, triglycerides and low HDL cholesterol; ambient and fasting glycemia; and low-grade systemic inflammation.^3^ Since lifestyle behaviors act unevenly across these domains, a change that improves one readout can move another in the opposite direction. In controlled trials, replacing carbohydrate with saturated fat lowers triglycerides while raising LDL cholesterol,^4^ red and white meat raise ApoB relative to plant protein,^5^ and structured exercise improves insulin sensitivity, triglycerides and HDL cholesterol far more than LDL cholesterol or ApoB.^6^

Viewing any single sensor or diet score in isolation therefore creates blind spots. Cutting carbohydrates can flatten a continuous glucose monitor (CGM) trace while raising atherogenic ApoB, depending on whether plant or animal foods replace those carbohydrates.^4,5^ Conversely, walking more each day can improve insulin sensitivity and inflammation while normoglycemic 24-hour glucose changes little.^6^ Large epidemiologic cohorts have struggled to evaluate these trade-offs together, including separating acute post-meal CGM excursions from chronic hyperinsulinemia, for three reasons: 1- to 2-day dietary recalls dilute habitual signals through day-to-day eating noise;^7,8^ single summary diet scores average opposing lipid and glycemic signals into one number;^9–12^ and habitual diet and device-measured movement are rarely placed on the same quantitative scale.^13–15^

Building on digital and precision nutrition cohorts that profiled postprandial glycemic and lipemic responses using smartphone logs and CGM,^16–20^ consumer metabolic health platforms now pair multiweek app-based food logging (largely assisted by artificial intelligence [AI] meal photos and text)^21^ with wearable activity tracking, 24-hour CGM and blood panels. Using 125,700 complete food-logged days from 2,641 nondiabetic US adults, we asked 5 questions on one standardized scale: how many days of AI-assisted logging separate habitual diet from daily noise; whether acute post-meal glucose spikes distinguish whole-food from refined carbohydrates on chronic fasting insulin; how whole plant versus animal substitutions for refined foods trade off across glucose, insulin, inflammation and ApoB; how this food-share substitution framework maps onto 12 standardized reconstructed diet scores, explaining why “low-carbohydrate” spans two opposite metabolic patterns; and how daily walking, strength training and vigorous cardio complement diet across cardiometabolic risk.

## Methods

### Study population

We conducted a cross-sectional analysis of deidentified data from adult US members of a consumer metabolic health program (Levels Health, Inc.) enrolled under decentralized, non-interventional research protocol LH-001 (Advarra IRB Pro00058897). Participants provided electronic informed consent with HIPAA authorization for research use of commercial laboratory results, wearable streams and app logs, and could receive real-time CGM and app feedback during membership. Food logs and activity data were drawn from the 90 days before and after an anchor blood draw (2023–2025; predominantly recorded after the draw and checked in pre- vs post-draw sensitivity analyses). Eligibility required at least 14 local calendar days with ≥800 kcal, recorded age band and sex, and no diabetes-range labs (HbA1c ≥6.5% or fasting glucose ≥126 mg/dL; n = 3,970). Excluding 661 participants with fewer than 14 days of positive wearable step counts and 668 missing ApoB, fasting insulin or triglycerides left 2,641 adults in the analytic sample (Figure 1A). Race, ethnicity, smoking, socioeconomic status and medication use were not recorded. Reporting follows STROBE-nut.^22^

**Figure 1.**
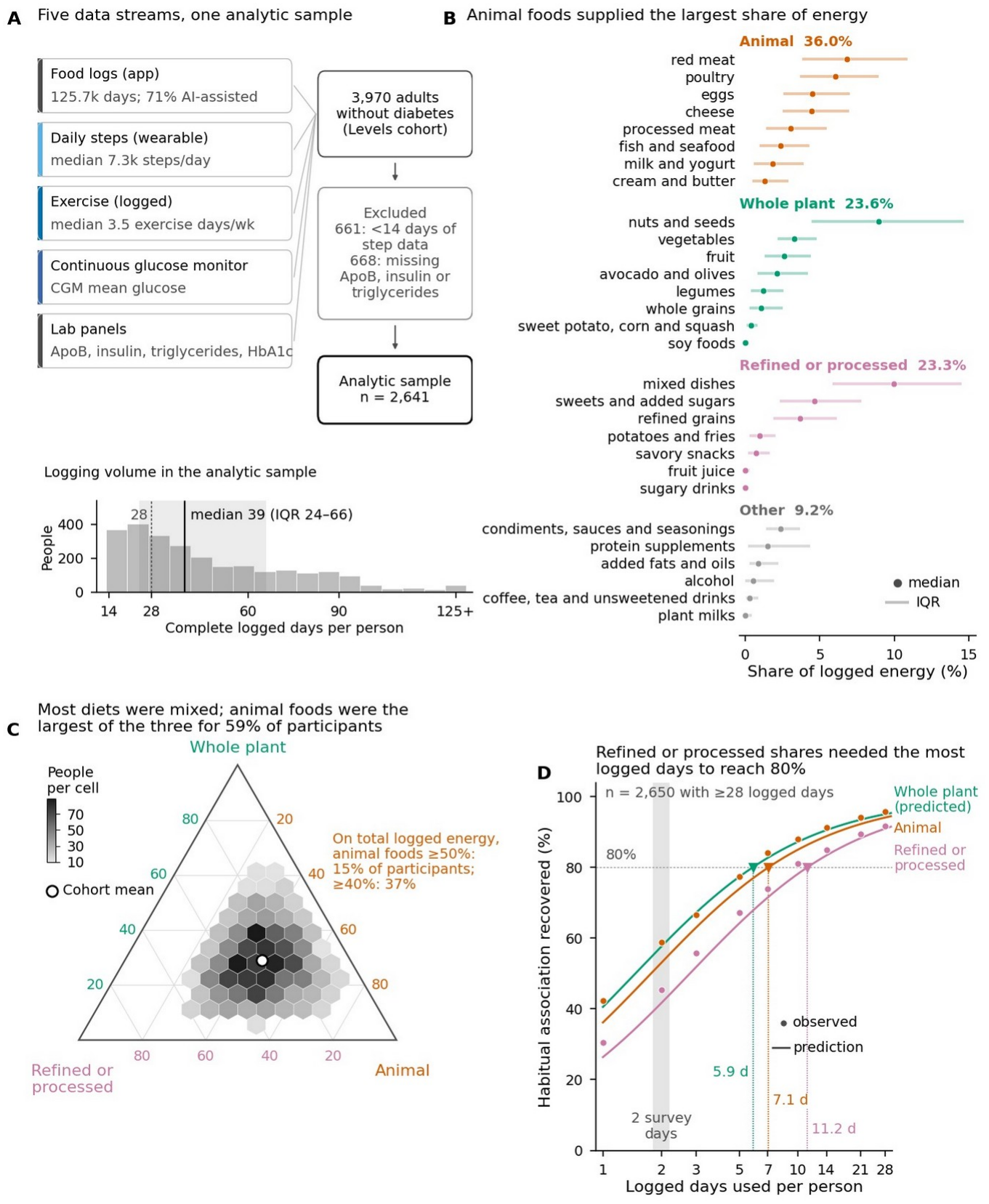
Diet composition and logging depth in a digital health cohort. (A) Participant flow from 3,970 adults without diabetes to the analytic sample (n = 2,641; exclusions shown on diagram); inset shows complete logged days per person and the median share of AI-assisted calories. (B) Share of logged energy across 29 food groups (median and interquartile range, n = 2,641); category headers give the median of each person’s category total. (C) Ternary distribution of whole plant, animal, and refined or processed calories renormalized to the 3 categories; hexagons show participants per cell (cells with <10 people suppressed, 10.7% of participants; open circle marks the cohort mean), and annotated animal-energy thresholds refer to total logged energy. (D) Fraction of the habitual diet–biomarker association recovered from k randomly drawn logged days among participants with ≥28 logged days (n = 2,650; marker-specific n = 922– 2,650). Points show observed means across associations (animal in place of whole plant for ApoB and LDL-C; refined or processed in place of whole plant for fasting insulin, triglycerides and 24-hour CGM mean glucose), scaled to the model-based habitual association; curves show the regression-dilution prediction 1/(1 + r/k) from the within- to between-person variance ratio r; triangles mark days required to reach 80%; and the shaded band marks 2 recall days, adjusted for age, sex, year, log energy intake and logging tier.

### Food logging and classification

Participants logged meals via free text or photograph parsed by a large language model (AI-assisted logging), or via database search (Nutritionix and Passio), barcode scan or saved recipes. For exposure construction, complete days used a 04:00 day boundary with 800 to 6,000 kcal (individual items <3,000 kcal), and each participant received a logging-quality tier (low, medium or high) reflecting energy plausibility and completeness (edge-case eligibility checks in Supplementary Methods).

Item names were mapped to 29 food groups by ordered text rules (Supplementary Methods 1) and combined into 3 headline categories:

- whole plant foods: vegetables, fruit, legumes, nuts and seeds, whole grains, avocado and olives, soy foods, and starchy vegetables (sweet potato, corn and squash);
- animal foods: red meat, processed meat, poultry, eggs, fish and seafood, cheese, cream and butter, and milk and yogurt;
- refined or processed foods: refined grains, sweets and added sugars, sugary drinks, fruit juice, savory snacks, white potatoes and fries, and mixed dishes (the largest subgroup, separated in sensitivity analyses).

Added fats and oils, alcohol, coffee and tea, condiments, plant milks and protein supplements formed an other-foods category; 3.4% of logged energy was unclassified. Exposures were each participant’s continuous shares of total logged energy over all complete days, with nonconsumers retained at 0%.

From the same logs, we reconstructed 12 standardized dietary pattern indices without dropping components, splitting composite dishes into ingredients, residualizing each score on log median daily calories^23^ and standardizing to cohort SD units: 3 plant-based indices (overall, healthful, unhealthful),^9^ Mediterranean,^10^ empirical inflammatory and insulinemic indices,^24,25^ 5 low-carbohydrate scores (overall, plant-based, animal-based, healthy, unhealthy)^26,27^ and fiber density (g/1,000 kcal), using food-group fat proxies where fatty-acid subfractions were unavailable. Five additional partial or exploratory reconstructions (DASH,^28^ AHEI-2010,^11^ HEI-2020,^12^ the Planetary Health Diet Index^29^ and a non-NOVA ultra-processed proxy) were evaluated separately in supplementary sensitivity analyses (Supplementary Methods 3 and 6; Supplementary Table S2).

### Physical activity and outcomes

Daily steps came from device-recorded counts (averaged over days with 500 to 50,000 steps) and exercise days per week of observed days from app-logged workouts. A secondary 4-modality model replaced exercise days with weekly hours of vigorous cardio, strength training and logged walking entered jointly alongside daily steps (Supplementary Methods 16). Routine laboratory markers were matched to the nearest available measurement within ±7 days of the anchor draw, with LDL-C (n = 586), HDL-C (n = 584) and fasting glucose (n = 575) available in subsets; standalone hsCRP (≤10 mg/L) was available from 2024 onward (n = 426 within ±90 days). Twenty-four-hour CGM mean glucose came from the companion study.^20^

Four composite risk axes were calculated as means of standardized markers (all log-transformed except raw HbA1c in the glycemic composite): lipoprotein (ApoB, LDL-C); insulin–triglyceride (fasting insulin, triglycerides, inverse HDL-C); glycemic (raw HbA1c, log CGM mean glucose, log fasting glucose); and inflammatory (log hsCRP within ±7 days of anchor draw, n = 393). Each axis was standardized to SD 1, with higher values indicating higher risk. Since LDL-C, HDL-C and fasting glucose were measured in 22% of the cohort, most participants contributed ApoB alone to the lipoprotein axis, insulin and triglycerides to the insulin–triglyceride axis, and HbA1c plus CGM glucose to the glycemic axis (Supplementary Methods 4).

### Statistical analysis

In the primary food-share substitution model, each log-transformed biomarker (including log HbA1c in individual-marker models) or composite axis was regressed by ordinary least squares with robust (HC3) standard errors on 4 non-reference energy-share terms: refined or processed, animal, other and unclassified foods (per 5% of energy, ∼100 kcal/d). Omitting whole plant foods holds total logged energy fixed, so coefficients model equal-calorie substitutions for whole plant foods and linear differences between coefficients estimate animal-for-refined exchanges.^30^ All primary models adjusted for daily steps (per 2,000/d), exercise days (per 1 d/wk), age band, sex, anchor year (2023–2024 pooled vs 2025), log median daily energy intake and logging-quality tier. To compare food exchanges, physical activity and named diets on one scale, estimates were also scaled per 1 SD of each exposure (exact SDs in Table 2 and Supplementary Methods 10). The Benjamini–Hochberg false discovery rate (FDR)^31^ was controlled across 40 primary marker tests, 20 axis tests and 48 primary score–axis tests; expanding the score–axis family to all 68 tests (including 5 supplementary indices) yielded identical q < 0.05 calls for the 48 shared tests (Supplementary Table S5).

Four secondary analyses extended the primary model. First, each of the 29 food groups was modeled against the rest of the diet and compared with its acute 2-hour post-meal glucose rise from the companion study.^20^ Second, logging depth was evaluated among participants with ≥28 complete days (n = 2,650, without activity terms) by subsampling 1 to 28 random days against classical regression-dilution predictions.^7,8^ Third, incremental R² beyond covariates partitioned variance uniquely explained by the primary food-share substitution model versus physical activity and compared it against individual diet scores (in-sample, adjusted and 10-fold repeated cross-validated; Supplementary Methods 3 and 9). Fourth, among full-cohort participants with repeat blood draws ≥60 days apart and ≥7 logged days in the 60 days through each draw date, within-person biomarker changes were regressed on within-person food-share and activity changes with person-clustered standard errors (Supplementary Methods 12). Full sensitivity analyses, including BMI, log triglycerides, pre- vs post-draw windows, logging granularity, mixed-dish separation, splines, logging tiers and language-model item relabeling, are detailed in Supplementary Methods 13–16. All tests were 2-sided.

### Patient and public involvement

Patients and members of the public were not involved in the design, conduct, reporting or dissemination plans of this research.

## Results

### Participants eat less refined food than the US average, across a wide plant-to-animal spectrum

The analytic sample included 2,641 nondiabetic adults, 55.8% female with a median BMI of 26.1 kg/m², who recorded a median of 39 complete food-logging days totaling 125,700 person-days around their anchor draw (Table 1; Figure 1A). Median AI-assisted logging accounted for 71% of calories. Animal foods supplied the largest median energy share at 36.0%, followed by whole plant foods at 23.6% and refined or processed foods at 23.3%, and served as the primary calorie source for 59% of participants (Figure 1B, C). Compared with US adults in NHANES, participants logged less than half as much refined or processed food, averaging 24.2% versus 59.3% of energy with only 3.9% of US adults at or below the full-cohort mean, and roughly twice as much whole plant and animal food (Supplementary Figure S2A).

**Table 1.**
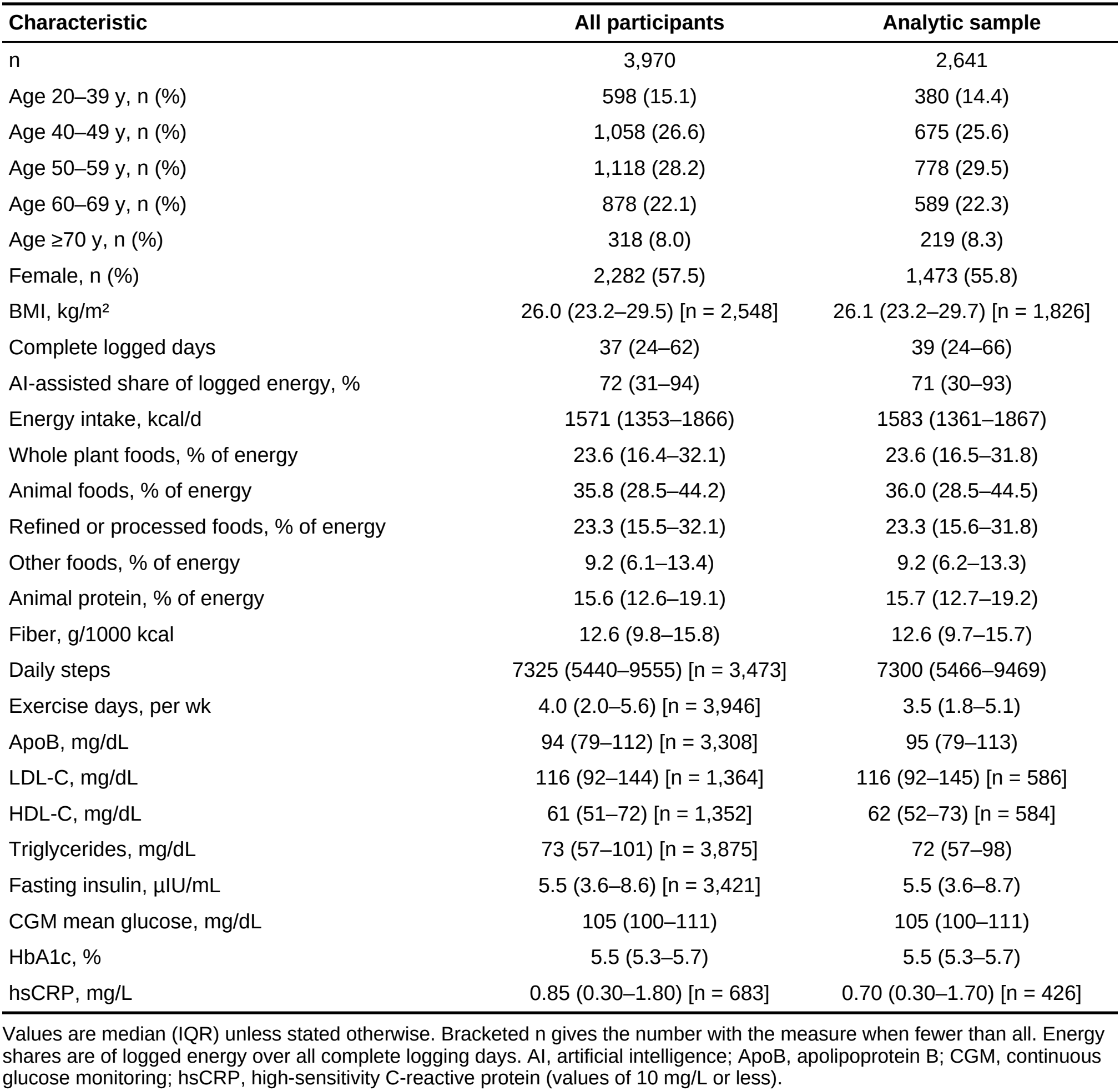
Characteristics of all participants and the analytic sample.

| **Characteristic** | **All participants** | **Analytic sample** |
|---|---|---|
| n | 3,970 | 2,641 |
| Age 20–39 y, n (%) | 598 (15.1) | 380 (14.4) |
| Age 40–49 y, n (%) | 1,058 (26.6) | 675 (25.6) |
| Age 50–59 y, n (%) | 1,118 (28.2) | 778 (29.5) |
| Age 60–69 y, n (%) | 878 (22.1) | 589 (22.3) |
| Age ≥70 y, n (%) | 318 (8.0) | 219 (8.3) |
| Female, n (%) | 2,282 (57.5) | 1,473 (55.8) |
| BMI, kg/m<sup>2</sup> | 26.0 (23.2–29.5) [n = 2,548] | 26.1 (23.2–29.7) [n = 1,826] |
| Complete logged days | 37 (24–62) | 39 (24–66) |
| AI-assisted share of logged energy, % | 72 (31–94) | 71 (30–93) |
| Energy intake, kcal/d | 1571 (1353–1866) | 1583 (1361–1867) |
| Whole plant foods, % of energy | 23.6 (16.4–32.1) | 23.6 (16.5–31.8) |
| Animal foods, % of energy | 35.8 (28.5–44.2) | 36.0 (28.5–44.5) |
| Refined or processed foods, % of energy | 23.3 (15.5–32.1) | 23.3 (15.6–31.8) |
| Other foods, % of energy | 9.2 (6.1–13.4) | 9.2 (6.2–13.3) |
| Animal protein, % of energy | 15.6 (12.6–19.1) | 15.7 (12.7–19.2) |
| Fiber, g/1000 kcal | 12.6 (9.8–15.8) | 12.6 (9.7–15.7) |
| Daily steps | 7325 (5440–9555) [n = 3,473] | 7300 (5466–9469) |
| Exercise days, per wk | 4.0 (2.0–5.6) [n = 3,946] | 3.5 (1.8–5.1) |
| ApoB, mg/dL | 94 (79–112) [n = 3,308] | 95 (79–113) |
| LDL-C, mg/dL | 116 (92–144) [n = 1,364] | 116 (92–145) [n = 586] |
| HDL-C, mg/dL | 61 (51–72) [n = 1,352] | 62 (52–73) [n = 584] |
| Triglycerides, mg/dL | 73 (57–101) [n = 3,875] | 72 (57–98) |
| Fasting insulin, µIU/mL | 5.5 (3.6–8.6) [n = 3,421] | 5.5 (3.6–8.7) |
| CGM mean glucose, mg/dL | 105 (100–111) | 105 (100–111) |
| HbA1c, % | 5.5 (5.3–5.7) | 5.5 (5.3–5.7) |
| hsCRP, mg/L | 0.85 (0.30–1.80) [n = 683] | 0.70 (0.30–1.70) [n = 426] |

Values are median (IQR) unless stated otherwise. Bracketed n gives the number with the measure when fewer than all. Energy shares are of logged energy over all complete logging days. AI, artificial intelligence; ApoB, apolipoprotein B; CGM, continuous glucose monitoring; hsCRP, high-sensitivity C-reactive protein (values of 10 mg/L or less).

### Roughly 1 to 2 weeks of AI-assisted logging captures habitual diet

Since daily eating fluctuated more within individuals than habitual diets differed between them, brief snapshots missed roughly half of the app-logged diet–biomarker signal. Regression-dilution predictions indicated that associations reached 80% of their habitual strength within 6 to 11 randomly sampled days across food categories, whereas 2 randomly sampled days recovered only 59% for animal foods and 45% for refined foods (Figure 1D). As a check on biological validity, logged fish and seafood intake correlated with measured blood omega-3 index at Spearman ρ = 0.38 across 91 participants, and 2-day cohort subsamples agreed in direction with survey-weighted NHANES slopes across 16 of 18 food–biomarker pairs, including every association significant in NHANES (Supplementary Figure S2B).

### Whole-food and refined carbohydrates raise post-meal glucose, yet diverge on fasting insulin

Mapping all 29 food groups individually across lipoprotein and insulin–triglyceride risk separated whole plant, animal and refined foods into distinct quadrants (Figure 2A). All 8 whole plant groups had favorable point estimates on both axes (6 meeting q < 0.05 on each), whereas all 8 animal groups had positive lipoprotein estimates (5 meeting q < 0.05) and 6 of 7 refined or processed groups had positive insulin–triglyceride estimates (4 meeting q < 0.05). Fish and seafood was a clear exception among animal foods, pairing neutral ApoB with 5.6% lower fasting insulin per 5% of energy.

**Figure 2.**
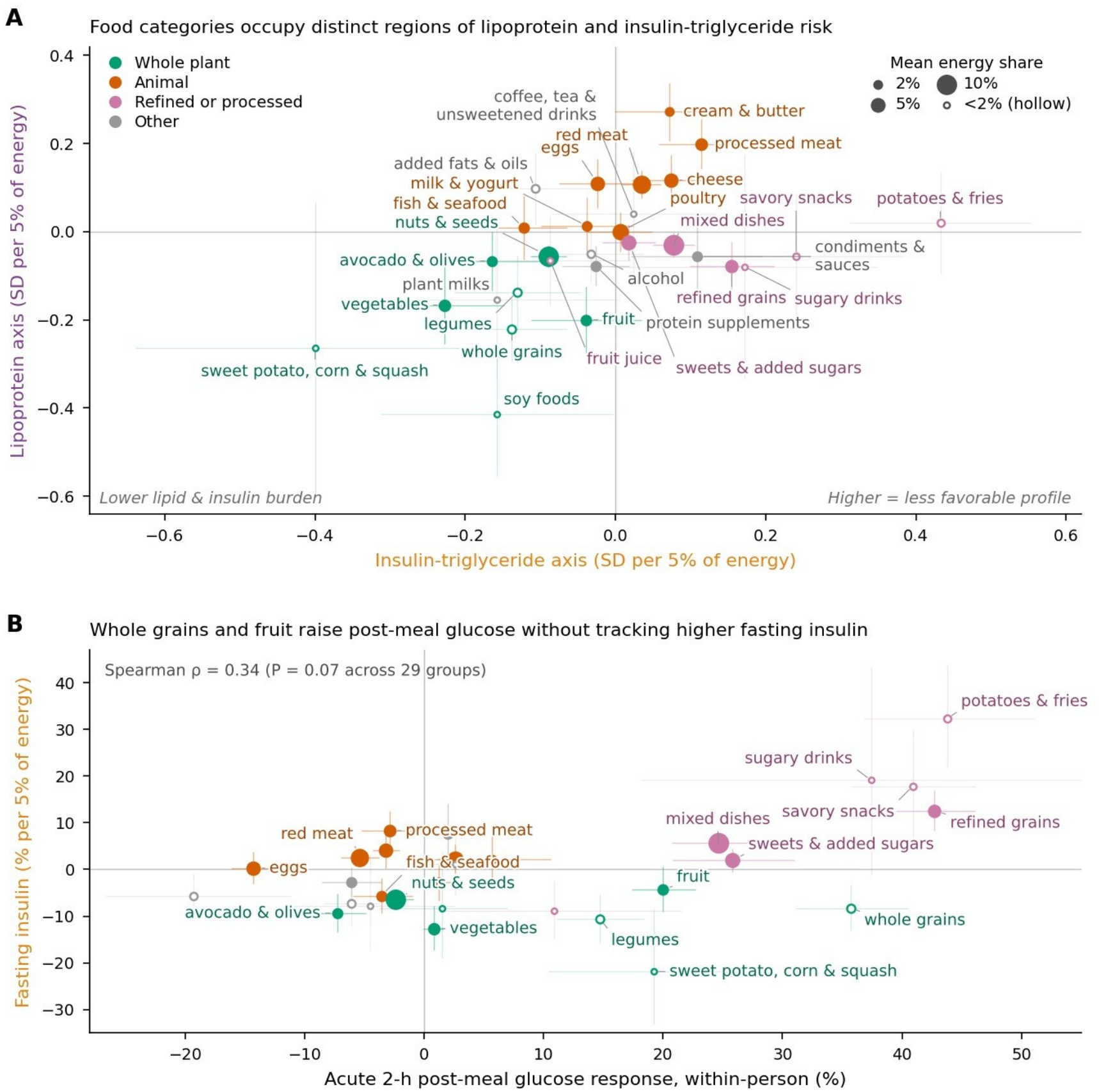
Individual food groups across lipoprotein and insulin–triglyceride risk profiles, alongside acute post-meal glucose responses. (A) Cross-sectional association of each of the 29 food groups with the Insulin–triglyceride axis (x) and Lipoprotein axis (y), in SD units per 5% of energy; marker area reflects mean energy share and fill denotes food category. (B) Acute within-person 2-hour post-meal glucose rise (x, % difference relative to each person’s typical meal from the companion meal-level random-effects model) plotted against the habitual between-person association with fasting insulin (y, % difference per 5% of energy). Between-person estimates (n = 2,641; error bars show 95% confidence intervals from robust standard errors) come from linear regressions of each log biomarker or axis on one food group at a time against the rest of the diet, adjusted for daily steps, exercise days, age, sex, year, log energy intake and logging tier. Potatoes & fries includes white potatoes in any form (55% of calories from fried forms), and sweet potato, corn & squash comprises other starchy vegetables. Hollow markers indicate the 12 groups averaging under 2% of energy, where a 5% contrast extrapolates beyond typical intake (Supplementary Figure S3). Higher axis values indicate less favorable risk profiles.

Comparing acute meal responses against chronic biomarkers revealed a sharp split (Figure 2B). How strongly a food raised 2-hour post-meal glucose correlated with 24-hour CGM mean glucose (ρ = 0.68, P < 0.001) but only weakly with habitual fasting insulin across the 29 food groups (ρ = 0.34, P = 0.07). Whole grains, fruit and refined grains all produced positive acute post-meal glucose rises above a person’s typical meal, at 35.7%, 20.0% and 42.7%, respectively. On chronic fasting insulin, however, refined grains (12.6% higher per 5% of energy), savory snacks, mixed dishes and white potatoes and fries tracked higher insulin, whereas whole grains tracked 8.3% lower fasting insulin and fruit showed a neutral, non-significant −4.3% estimate (95% CI −8.9% to +0.6%), with neither elevated on 24-hour CGM glucose in primary one-group models (fruit was +0.88%, q = 0.031, in simultaneous 29-group models; Supplementary Figure S3).

### Plant and animal substitutions for refined foods diverge on ApoB

Since cutting one food at fixed calorie intake means adding another, equal-energy substitution models tested what shifts across all 4 biomarker axes when calories move out of refined or processed foods (Figure 3A; Table 2). Substituting whole plant foods in place of refined foods aligned favorably on every domain: each 5% of energy, roughly 100 kcal/d, tracked 6.1% lower fasting insulin, 10.6% lower hsCRP, 1.2% lower 24-hour CGM glucose and 0.8% lower ApoB (per-SD estimates in Table 2).

**Table 2.** Differences in 4 marker axes, ApoB and fasting insulin per 1 SD of food exchanges, physical activity and selected diet scores.

| **Exposure (1 SD)** | **Lipoprotein axis, SD** | **Insulin–triglyceride axis, SD** | **Glycemic axis, SD** | **Inflammatory axis, SD** | **ApoB, %** | **Fasting insulin, %** |
|---|---|---|---|---|---|---|
| Whole plant in place of refined or processed (11.8% of energy) | −0.07 (−0.11, −0.02) | −0.21 (−0.25, −0.17) | −0.22 (−0.26, −0.17) | −0.24 (−0.36, −0.12) | −1.8 (−3.0, −0.6) | −13.8 (−16.3, −11.3) |
| Animal in place of refined or processed (12.9% of energy) | 0.18 (0.13, 0.23) | −0.06 (−0.11, −0.01) | −0.13 (−0.18, −0.08) | 0.03 (−0.10, 0.15) | 5.0 (3.6, 6.4) | −4.0 (−7.1, −0.9) |
| Animal in place of whole plant (12.9% of energy) | 0.25 (0.21, 0.30) | 0.17 (0.12, 0.22) | 0.11 (0.06, 0.16) | 0.29 (0.17, 0.41) | 7.2 (5.7, 8.6) | 13.0 (9.3, 16.7) |
| Daily steps (3,155 steps/d) | −0.07 (−0.11, −0.03) | −0.17 (−0.21, −0.13) | 0.02 (−0.02, 0.06) | −0.15 (−0.25, −0.05) | −1.8 (−3.0, −0.6) | −9.0 (−11.6, −6.4) |
| Exercise days (2.0 d/wk) | −0.03 (−0.07, 0.01) | −0.13 (−0.17, −0.08) | −0.12 (−0.16, −0.08) | −0.10 (−0.21, 0.01) | −0.9 (−2.1, 0.3) | −8.4 (−11.1, −5.7) |
| Mediterranean score | −0.09 (−0.13, −0.05) | −0.16 (−0.19, −0.12) | −0.08 (−0.12, −0.05) | −0.24 (−0.34, −0.14) | −2.4 (−3.4, −1.3) | −9.1 (−11.4, −6.7) |
| Healthy low-carbohydrate score | −0.09 (−0.13, −0.05) | −0.17 (−0.20, −0.13) | −0.16 (−0.19, −0.12) | −0.15 (−0.25, −0.05) | −2.3 (−3.3, −1.2) | −11.5 (−13.8, −9.3) |
| Animal-based low-carbohydrate score | 0.18 (0.14, 0.21) | 0.03 (−0.01, 0.06) | −0.04 (−0.07, 0.00) | 0.09 (−0.01, 0.19) | 4.9 (3.8, 6.0) | 2.7 (0.2, 5.4) |
| Empirical inflammatory index (EDIP) | 0.08 (0.05, 0.12) | 0.15 (0.12, 0.19) | 0.12 (0.09, 0.16) | 0.15 (0.05, 0.24) | 2.3 (1.2, 3.4) | 10.8 (8.1, 13.6) |

Values are estimates (95% CI) per 1 SD of the exposure in the analytic sample (n = 2,641; inflammatory axis, n = 393). Axes are in SD units; ApoB and fasting insulin are % differences. Food exchanges are at equal energy, scaled by the SD of the energy share of the food added (given in parentheses), from the main model adjusted for daily steps, exercise days, age, sex, year, log energy intake and logging tier. Diet scores were entered one at a time with the same covariates and are relative to this cohort. Estimates are cross-sectional associations. After adjustment for BMI (n = 1,826), lipoprotein estimates were unchanged, insulin–triglyceride estimates retained about half their magnitude for whole plant in place of refined or processed foods (53%) and 61% to 72% for activity, and the insulin–triglyceride estimate for animal in place of whole plant foods was removed (Supplementary Table S20). All exposures and outcomes are in Supplementary Tables S5 and S16. ApoB, apolipoprotein B.

**Figure 3.**
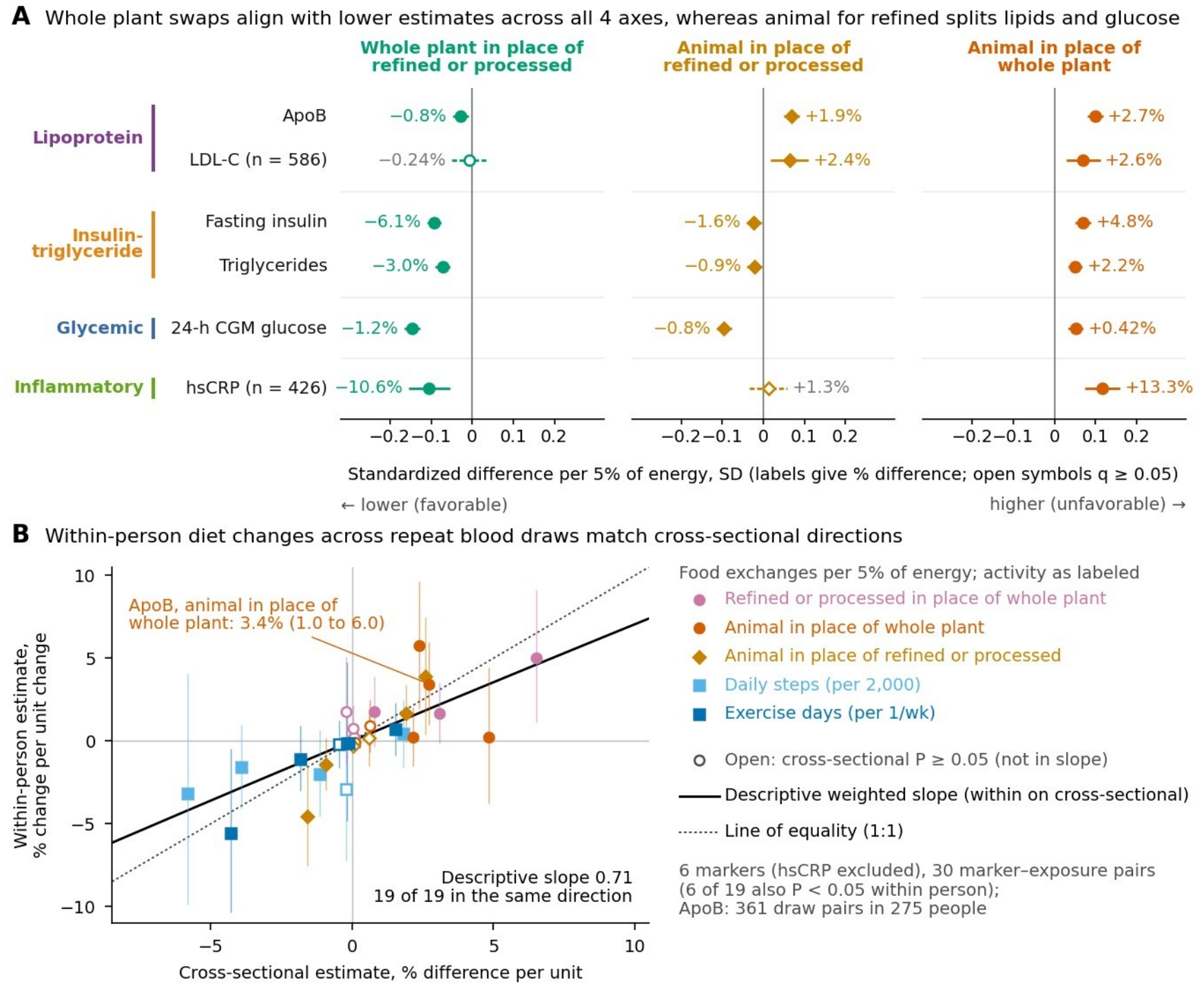
Equal-energy food exchanges across 6 clinical biomarkers, with within-person validation across repeat blood draws. (A) Cross-sectional differences per 5% of energy across 6 clinical biomarkers grouped on the y-axis by cardiometabolic domain for whole plant in place of refined or processed foods (left, green circles), animal in place of refined or processed foods (middle, amber diamonds), and animal in place of whole plant foods (right, vermilion circles), plotted in standardized biomarker SD units with percentage differences annotated beside each 95% confidence interval (open symbols and dashed lines denote false-discovery-rate q ≥ 0.05 across 40 marker tests; analytic sample n = 2,641; LDL-C n = 586; hsCRP n = 426; adjusted for daily steps, exercise days, age, sex, year, log energy intake and logging tier). (B) Within-person biomarker change between consecutive blood draws ≥60 days apart plotted against the corresponding cross-sectional estimate, using food logs from 60 days before through each draw date (≥7 complete local calendar days required; adjusted for change in log energy and inter-draw interval with person-clustered standard errors; ApoB: 361 draw pairs in 275 individuals, 202 in the analytic sample; wider lipid samples n = 1,173 and 1,164 for cross-sectional LDL-C and HDL-C). The solid line shows the descriptive inverse-variance weighted slope (0.71) through the origin across the 19 pairs selected by cross-sectional P < 0.05.

Substituting animal foods in place of refined foods instead pulled glycemia and lipids in opposite directions, tracking 0.8% lower 24-hour CGM glucose alongside 1.9% higher ApoB and 2.4% higher LDL-C per 5% of energy, with unchanged HbA1c (Figure 3A; Table 2). Compared directly with whole plant foods, animal foods aligned with less favorable values on all 4 axes, led by 2.7% higher ApoB per 5% of energy and higher hsCRP.

Within-person and adiposity checks clarified which contrasts reflected fixed traits or body mass. Among participants with repeat blood draws at least 60 days apart (n = 83 to 360 across outcomes), within-person shifts agreed in direction for 26 of 30 marker–exposure pairs and all 19 associations selected by cross-sectional P < 0.05, with 6 reaching P < 0.05 within person at a descriptive weighted slope of 0.71 (Figure 3B): inside the same person, shifting from whole plant toward refined foods tracked 5.0% higher fasting insulin per 5% of energy, and shifting toward animal foods tracked 3.4% higher ApoB with minimal change in insulin. Adjusting for BMI (n = 1,826) left the animal-food ApoB elevation 95% intact and retained 55% of the lower fasting insulin for whole-plant swaps and 69% for daily steps, whereas the animal-versus-whole-plant fasting-insulin difference attenuated by more than 90% after BMI adjustment (Supplementary Table S20A). Adjusting ApoB for triglycerides kept the animal-for-whole-plant ApoB association positive (+2.14%, 95% CI 1.66% to 2.63%, versus +2.72% unadjusted), while attenuating the corresponding estimates for whole plant in place of refined foods (+0.01%) and daily steps (−0.09%) close to zero (Supplementary Table S20B).

### Named diet scores map onto broad food substitutions, separating healthy from animal-based low-carbohydrate diets

Evaluated on the same 4 axes, the 12 standardized diet scores organized directly onto this food-substitution geometry (Figure 4A, B). The 4 patterns favorable on every axis (fiber density, the healthful plant-based index, Mediterranean and healthy low-carbohydrate) clustered around whole plant in place of refined foods, whereas unhealthful plant-based, empirical inflammatory and insulinemic, and unhealthy low-carbohydrate scores clustered at the opposite pole.

**Figure 4.**
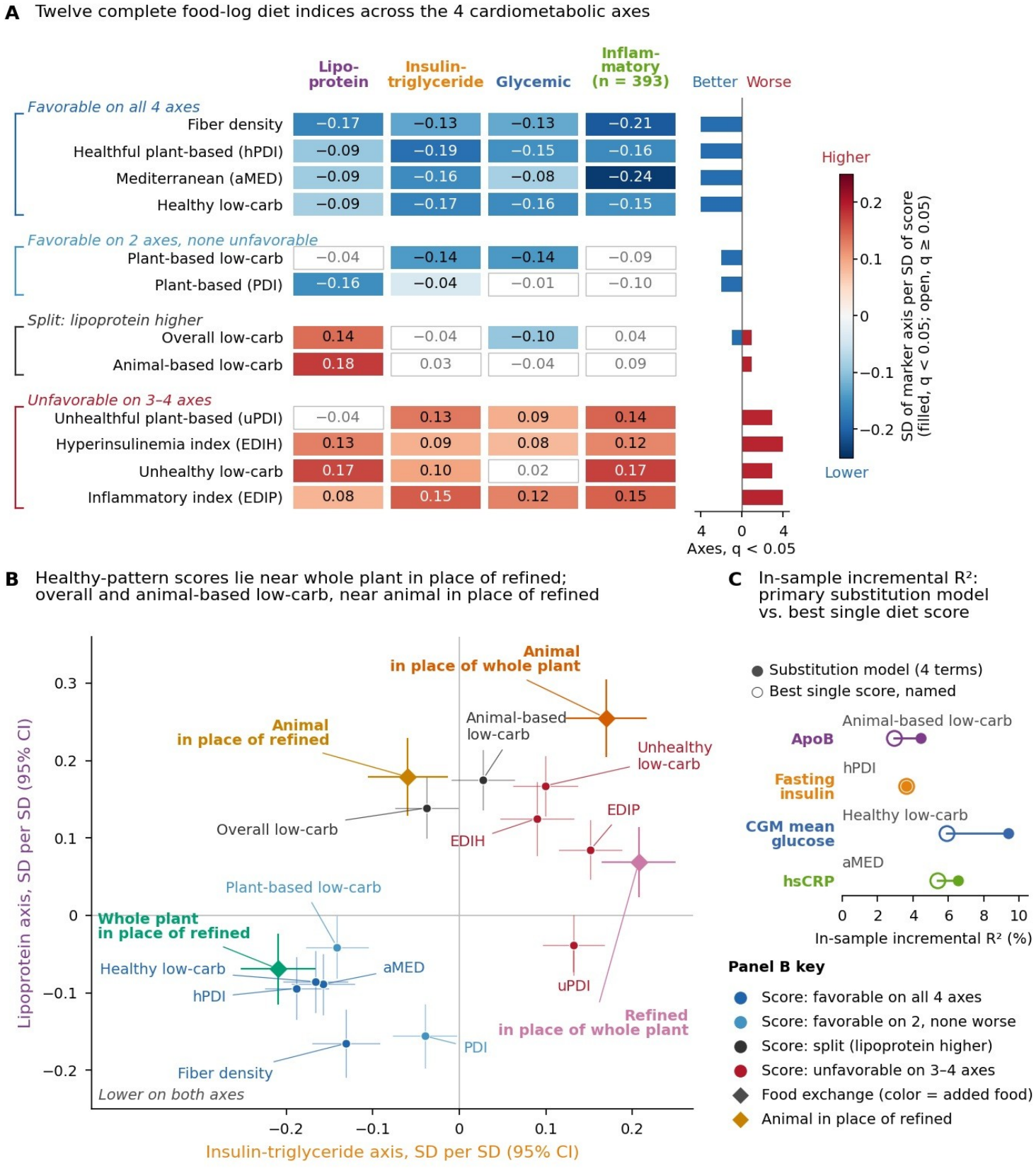
Twelve standardized dietary pattern scores and equal-energy food exchanges on the same cardiometabolic axes. (A) Cross-sectional associations of 12 energy-residualized, cohort-standardized diet scores with the Lipoprotein, Insulin–triglyceride, Glycemic and Inflammatory axes (SD per 1 SD of score; n = 2,641; Inflammatory axis n = 393; hsCRP n = 426). Filled cells meet false-discovery-rate q < 0.05 across 48 primary score–axis tests (identical q < 0.05 calls for the 48 shared tests when expanded to 68 tests including 5 supplementary indices); right-hand bars count favorable (lower) and unfavorable (higher) axes per score, defining the 4 score groupings. (B) Joint placement of the 12 primary diet scores (circles, colored by grouping in A) and equal-energy food exchanges (diamonds, per 1 SD of the replacement food share: animal 12.9%, refined or processed 11.7%, whole plant 11.8% of energy) on the Insulin–triglyceride (x) and Lipoprotein (y) axes, with 95% confidence intervals. (C) In-sample incremental variance explained (R², %) within app food logs across ApoB, fasting insulin, 24-hour mean glucose and hsCRP by the primary food-share substitution model (4 outcome-weighted non-reference terms) versus the single strongest of the 12 primary fixed-weight diet scores (1 model term), adjusted for age, sex, year, log median energy intake, logging tier, daily steps and exercise days (adjusted, 10-fold repeated cross-validated and nested training-fold-selected incremental R², plus HDL-C outside the panel, in Supplementary Table S5B). Five additional partial or exploratory scores (DASH, AHEI-2010, HEI-2020, PHDI and a non-NOVA ultra-processed proxy) are reported separately in Supplementary Tables S2, S5–S6 and Supplementary Figure S8.

This map explains why “low-carbohydrate” encompasses two metabolically opposite diets (Table 2; Figure 4B). Four of the 5 low-carbohydrate scores, excluding unhealthy low-carbohydrate, tracked lower 24-hour CGM glucose with unchanged HbA1c. Yet the healthy low-carbohydrate score mirrored the Mediterranean score on every axis, with ApoB 2.3% versus 2.4% lower per SD (whereas the separate plant-based low-carbohydrate score was −1.1%, q = 0.077), while the animal-based low-carbohydrate score sat beside animal-for-refined swaps with 4.9% higher ApoB and modestly higher fasting glucose. Since any single fixed-weight score averages across opposing lipid and glycemic signals, the primary food-share substitution model (4 non-reference terms) explained more in-sample variance than the strongest single score on ApoB, 24-hour CGM glucose and hsCRP (Figure 4C); in 10-fold repeated cross-validation, the food-share model retained clear gains for ApoB and 24-hour CGM glucose, with smaller differences for fasting insulin and hsCRP (Supplementary Table S5B).

### Diet tracks primarily ApoB, whereas daily steps, strength training and cardio track insulin, inflammation and glucose

More active participants ate slightly more whole plant foods, averaging 28.1% of energy in the top step decile versus 22.8% in the bottom decile (Figure 5A). Once adjusted for one another, diet and physical activity aligned with largely distinct biomarkers (Figure 5B): food composition uniquely explained over 6 times as much lipoprotein variance as activity (4.5 vs 0.7 percentage points), whereas movement explained more insulin–triglyceride variance (5.8 vs 3.2 points) and nearly all explained HDL-C variance (4.2 vs 0.2 points), with shared variance never exceeding 2.2 points.

**Figure 5.**
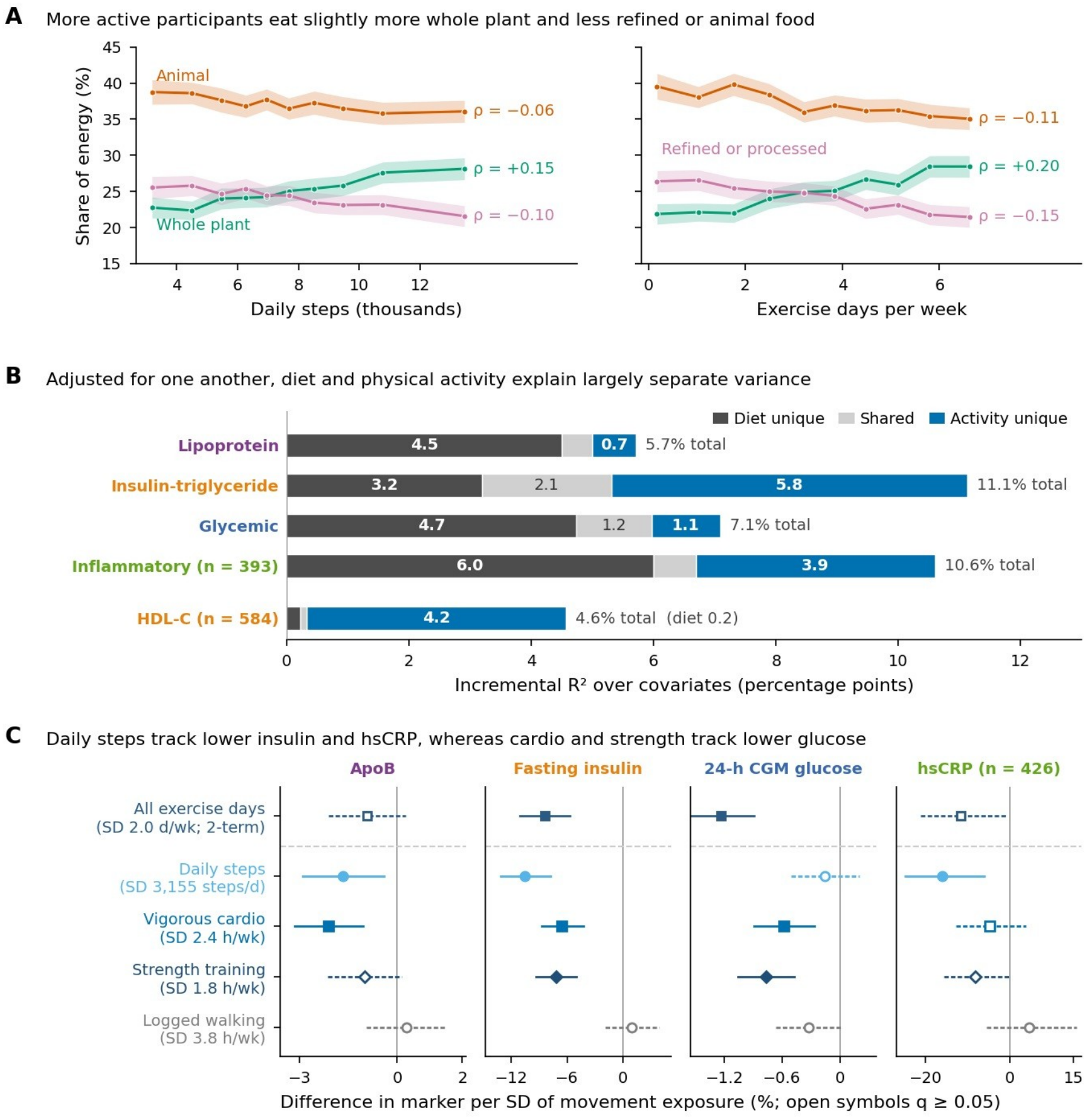
Complementary cardiometabolic profiles of diet, daily walking and structured exercise modalities. (A) Mean energy shares (95% confidence intervals) of whole plant, animal, and refined or processed foods across deciles of daily steps and exercise days (264–265 participants per decile), with Spearman correlations (ρ). (B) Stacked in-sample incremental variance explained (R², percentage points over covariates) uniquely by diet shares (charcoal), shared between diet and physical activity (gray), and uniquely by daily steps and exercise days (blue) across the 4 axes and HDL-C. (C) Percentage differences across ApoB, fasting insulin, 24-hour mean glucose and hsCRP per 1 SD of all logged exercise days (2.0 d/wk, primary 2-term model above dashed line; open symbols q ≥ 0.05 across 40 primary marker tests) and per common full analytic-sample SD of wearable daily steps (3,155 steps/d), vigorous cardiovascular exercise (2.4 h/wk), strength training (1.8 h/wk) and logged walking (3.8 h/wk) modeled simultaneously alongside food shares (below dashed line; open symbols denote q ≥ 0.05 across 16 modality tests). Analytic sample n = 2,641 (Inflammatory axis n = 393; HDL-C n = 584; hsCRP n = 426), adjusted for age, sex, year, log median energy intake and logging tier.

Within physical activity, walking volume and structured workouts also aligned with different outcomes (Table 2; Figure 5C). Higher daily steps tracked lower fasting insulin, hsCRP and ApoB even though 24-hour CGM glucose stayed flat. By contrast, strength training and vigorous cardio both tracked lower 24-hour CGM glucose and fasting insulin, and vigorous cardio additionally tracked lower ApoB, 3.1% lower LDL-C and 2.8% higher HDL-C per 2.4 h/wk. Logged walking added no signal beyond device-measured daily steps.

### Sensitivity and robustness analyses

Primary findings held across logging-mode, timing, classification and specification checks (Supplementary Figures S1–S8; Supplementary Tables S4–S6, S9, S12–S14, S17–S24). Across thirds of AI-assisted logging share, primary animal-food slopes for ApoB (P = 0.69) and refined-food slopes for fasting insulin (P = 0.09) were indistinguishable, whereas the secondary animal-food slope for fasting insulin was smaller in predominantly manual loggers (P < 0.001) for an association that attenuated after BMI adjustment. Primary ApoB and fasting-insulin slopes also persisted across pre-draw and post-draw logging windows, calorie-plausibility tiers, mixed-dish disaggregation and independent language-model item relabeling. Across habitual diets spanning 19% to 60% animal calories and 6% to 44% refined calories, relationships were continuous with no threshold. Mutual adjustment between diet and activity attenuated individual marker estimates by a median of 17% (43% for exercise days with ApoB), and 1 of 16 prespecified diet–activity interactions met the false discovery threshold (weaker animal-vs-plant fasting-insulin difference in more active adults, q = 0.040). Food-group slopes for rarely consumed items such as white potatoes represent extrapolations beyond typical intake, and whole-grain and fruit null associations on 24-hour glucose held in both primary and highest-tier one-group models. Results for the 5 additional partial or exploratory diet scores (including HEI-2020 omitting 40 of 100 moderation points), full cross-validated R² benchmarks including HDL-C and nested training-fold selection, laboratory fasting glucose contrasts and common-SD modality tables appear in Supplementary Tables S5–S6, S21 and S24B.

## Discussion

Measuring diet, wearable movement, 24-hour CGM and blood panels together in 2,641 nondiabetic adults exposes cardiometabolic trade-offs that single sensors or summary diet scores miss, showing that dietary quality and physical activity align with largely non-overlapping biomarker pathways.

These free-living associations align closely with controlled trials and point toward specific dietary patterns. Controlled feeding studies show that saturated fat in place of carbohydrate raises LDL cholesterol while lowering triglycerides,^4^ red and white meat raise ApoB relative to plant protein,^5^ omnivorous diets raise LDL cholesterol relative to vegan diets in identical twins,^32^ and ultra-processed diets drive excess energy intake relative to unprocessed foods.^33^ In our cohort, a whole-plant–forward diet was the only broad pattern aligned favorably across lipoproteins, insulin–triglycerides, glycemia and inflammation, placing Mediterranean and healthy low-carbohydrate patterns together on every axis. Notably, fish and seafood stood out as the clear exception among animal foods, pairing neutral ApoB with lower fasting insulin and insulin–triglyceride burden, which suggests that plant-forward or pescatarian dietary patterns may best optimize cardiometabolic risk across all four domains. By contrast, an animal-heavy low-carbohydrate pattern traded lower 24-hour CGM glucose for 4.9% higher ApoB per SD and slightly higher fasting glucose.^26,27^ Across mixed diets spanning 19% to 60% animal calories and 6% to 44% refined calories, associations were continuous without a threshold, so incremental 100- to 200-kcal/d shifts toward whole plant foods tracked proportional biomarker differences.

Three practical takeaways follow for precision nutrition research and clinical assessment. First, capturing habitual diet does not require indefinite manual weighing: 6 to 11 days of lightweight AI-assisted food logging (71% median participant AI share) were predicted to recover 80% of habitual diet–biomarker signal, compared with 45% to 59% from 2 days empirically (42% to 58% modeled), offering a scalable digital phenotyping tool. Second, a CGM trace cannot be read in isolation: animal-for-refined substitutions tracked lower 24-hour CGM glucose alongside higher ApoB, and acute post-meal glucose rises did not equate fruit and whole grains with refined starches on chronic fasting insulin,^17–19^ underscoring why single-sensor glucose tracking misses lipid and insulin trade-offs captured by ApoB and fasting insulin. Third, diet and exercise align with distinct cardiometabolic domains. Echoing exercise trials and wearable or strength-training meta-analyses,^6,34,35^ food composition accounted for most explained ApoB variance, daily walking tracked lower insulin and hsCRP despite flat 24-hour CGM, and strength training and vigorous cardio tracked lower 24-hour CGM glucose; assessing cardiometabolic risk therefore requires evaluating diet and movement together.

Several internal checks argue against generic healthy-user bias. Unmeasured health consciousness would shift all markers favorably together, yet animal-for-refined intake tracked lower CGM glucose alongside higher ApoB in the same people, 2-day subsamples matched significant US population slopes in NHANES despite lower refined intake, and within-person repeat-draw shifts agreed in direction across all 19 cross-sectionally significant pairs (6 individually P < 0.05). Adjusting for BMI and triglycerides further clarified that leanness does not protect against diet-related ApoB elevation: while BMI adjustment attenuated part of the fasting-insulin associations, whole-plant insulin associations largely persisted at equal BMI, and animal-food ApoB elevations remained 95% intact after BMI adjustment and remained positive after triglyceride adjustment (+2.14% versus +2.72% unadjusted).

Several limitations warrant consideration. First, the primary design is cross-sectional and lacks records on medications (notably statins and glucose-lowering therapies), smoking, race, ethnicity and socioeconomic status, so these population-level observational associations do not establish causal effects or predict how an individual will respond to a specific dietary change; unrecorded statin use could bias ApoB slopes in either direction if usage differed across diets. Second, most food logs were recorded after the anchor blood draw inside a program providing real-time feedback (though pre-draw and post-draw estimates were consistent), mixed dishes formed a large share of refined foods, and classification audits used language models rather than blinded dietitian coding. Third, participants were health-engaged members who logged less refined food than US adults via AI photo and text estimates that can misestimate portion sizes and underreport total calories,^21^ limiting direct extrapolation of absolute intakes. Fourth, hsCRP, LDL-C and HDL-C were measured in smaller subsets, widening confidence intervals, and missing sodium and fatty-acid subfractions required food-group fat proxies for Mediterranean and healthy/unhealthy low-carbohydrate indices while confining partial reconstructions of DASH, AHEI-2010 and HEI-2020 to supplementary sensitivity analyses.

Despite these limitations, 1 to 2 weeks of free-living digital food and wearable logging separates lipoprotein, insulinemic, glycemic and inflammatory signatures obscured by short recalls or single sensors, and illustrates how plant-forward or pescatarian diets and distinct movement modalities align with complementary, largely non-overlapping cardiometabolic pathways.

## Supporting information

Supplementary Tables (CSV)

STROBE-nut Checklist

## Data Availability

Deidentified individual-level data cannot be shared publicly because of participant privacy protections and the terms of electronic informed consent under protocol LH-001; qualified researchers may submit data-access inquiries to Levels Health, Inc. and the corresponding author, subject to institutional review and data-use agreements. The supplementary CSV tables provide aggregate estimates. Analysis and figure code, aggregate source-data tables, and a technical repository guide are publicly available under an MIT license at https://github.com/PrecisionLongevity/levels-diet-activity-paper-code (release v1.0, commit 29d655d); refitting participant-level models requires authorized access to the restricted study data and companion inputs.

## Acknowledgments

The authors thank the Levels Health, Inc. members who consented to participate in research. Author responsibilities were as follows: PG and ML designed the research, conducted the statistical analyses, interpreted the findings, drafted and critically revised the manuscript, and share equal first and senior authorship; both authors read and approved the final manuscript. PG and ML serve as guarantors and accept full responsibility for the work and the conduct of the study, had access to the data and controlled the decision to publish.

## Declaration of generative AI use

Participants’ free-text and photograph food entries were nutrient-estimated in the mobile app by an OpenAI large language model (AI-assisted logging), and language models were used for the 300-item classification consistency check and the 30,413-item relabeling sensitivity analysis, as described in Methods and Supplementary Methods 14–15. During manuscript preparation, the authors used Anthropic Claude, OpenAI models and Google Gemini to assist with drafting analysis and figure scripts, and writing prose: the authors independently reviewed all statistical outputs, manuscript edits and citations and take full responsibility for the content of the publication.

## Abbreviations

AHEI: Alternative Healthy Eating Index
AI: artificial intelligence
ApoB: apolipoprotein B
CGM: continuous glucose monitoring
DASH: Dietary Approaches to Stop Hypertension
FDR: false discovery rate
HEI: Healthy Eating Index
hsCRP: high-sensitivity C-reactive protein
NHANES: National Health and Nutrition Examination Survey.

