## Supplementary Material for "Multiweek digital food logging and wearable activity resolve diet and exercise trade-offs across glucose, insulin, inflammation, and apolipoprotein B"

> **Note on Supplementary Tables S1–S24 and Public Code Repository:** To keep this document concise and machine-readable, all 24 supplementary tables (30 individual CSV files plus Table_S00_Index.csv) are provided in the companion Supplementary Tables CSV archive (.zip) and indexed in the **Directory of Supplementary Tables** at the end of this file. Analysis and figure code, aggregate source-data tables, and a technical repository guide are publicly available under an MIT license at https://github.com/PrecisionLongevity/levels-diet-activity-paper-code (release v1.0, commit 29d655d).

#### Contents

This supplement is organized into two parts to separate clinical and biological extensions (**Part I**) from dietary-coding dictionaries and measurement audits (**Part II**).

##### Part I. Extended Biological and Clinical Analyses



- **Supplementary Methods:** Overview, Methods 3–4, 7–13, and 16
- **Supplementary Figure S1.** Logging-depth curves across individual biomarkers (1 to 28 days)
- **Supplementary Figure S2.** US adult comparison in NHANES 2005–2016 and pre- versus post-draw stability
- **Supplementary Figure S4.** Three-category diet composition triangle maps (observed cell means vs linear contours)
- **Supplementary Figure S5.** Dose-response shape and spline linearity across intake tenths
- **Supplementary Figure S6.** Mutual adjustment of diet and physical activity terms
- **Supplementary Figure S8.** Named-diet maps on the Glycemic and Inflammatory versus Lipoprotein axes
- **Companion CSV Tables (Part I):** Tables S3–S10, S15–S16, S18–S21, and S24B



##### Part II. Dietary Assessment, Classification Rules and Robustness Audits



- **Supplementary Methods:** Methods 1–2, 5–6, and 14–15
- **Supplementary Figure S3.** Food-map sensitivity to simultaneous 29-group adjustment and highest logging tier

- **Supplementary Figure S7.** Stability of diet-score rankings across construction variants and logging subsets
- **Companion CSV Tables (Part II):** Tables S1–S2, S11–S14, S17, S22–S23, and S24A

---

### Supplementary Methods

#### Overview of Analytic Sample and Primary Model

Unless noted otherwise, cohort analyses include the 2,641 participants without diabetes who had complete anchor laboratory data (apolipoprotein B [ApoB], fasting insulin, triglycerides and HbA1c), 24-hour continuous glucose monitoring (CGM) mean glucose, and met cohort eligibility screening of at least 14 local calendar days with ≥800 kcal and at least 14 days with positive wearable step counts within ±90 days of the anchor draw. Exposure construction used a 04:00 day boundary with 800 to 6,000 kcal/d (individual rows ≤0 or ≥3,000 kcal excluded) for food shares and days with 500 to 50,000 steps for mean daily steps; 2 participants had 13 exposure-defined food days and 1 had fewer than 14 qualifying step days, and restricting to the 2,638 participants meeting both strict exposure thresholds left the primary ApoB contrast virtually unchanged (+2.73% vs +2.72% per 5% of energy for animal in place of whole plant foods). Routine laboratory markers were matched separately to the nearest available measurement within ±7 days of the anchor draw; standalone hsCRP used draws within ±90 days ($n = 426$), whereas the Inflammatory axis used hsCRP within ±7 days ($n = 393$). Each log-transformed biomarker (including log HbA1c in individual-marker models) or standardized composite axis was regressed by ordinary least squares (OLS) on the energy shares of refined or processed, animal, other and unclassified foods (each scaled per 5% of total logged energy), daily steps (per 2,000/d), exercise days (per 1 d/wk of observed days), age band, sex, anchor year (2023–2024 pooled vs 2025), log median daily energy intake and logging-quality tier, using heteroskedasticity-consistent (HC3) standard errors. Whole plant foods serve as the omitted category, so each food coefficient estimates an equal-energy substitution for whole plant foods, and pairwise differences between coefficients estimate substitutions between other categories. Log-biomarker differences are reported as $100 \times (\exp[\beta] - 1)$, and composite axes in SD units (higher values less favorable). Benjamini–Hochberg false discovery rate (FDR) control was applied across the 40 primary marker tests, 20 axis tests and 48 primary diet-score axis tests; expanding the score–axis family to all 68 tests (including 5 supplementary partial or exploratory scores) yielded identical $q < 0.05$ calls for the 48 shared tests (numeric $q$ values in Table S5 reflect the 68-test family).

#### Supplementary Methods 1. Food identity and 29 food groups (Table S1)

Logged item titles were lowercased, stripped and whitespace-collapsed, then matched to canonical food identities from the companion meal-level CGM study (84.4% of item rows and 80.2% of logged energy mapped). Thirty-eight ordered regular-expression rules assigned each mapped label (or normalized raw title when unmapped) to 1 of 29 food groups on a first-match-wins basis (Table S1). Rules proceed from supplements, beverages and explicit ingredient overrides through composite mixed dishes, sweets, meats, fish, eggs, dairy, plant proteins, fats, condiments, savory snacks, starches and grains to fruit and vegetables. Burgers, sandwiches, pizza, soups and named composite salads are grouped as mixed dishes, whereas standalone burger patties map to red meat, mayonnaise to added fats and oils, and jerky or poultry sausages to processed meat. Manual review of the 25 highest-energy titles per group corrected misclassifications; 3.4% of logged energy remained unclassified.

#### Supplementary Methods 2. Three broad food categories and logging-quality tiers

The 29 groups were aggregated into whole plant foods (vegetables, fruit, legumes, nuts and seeds, whole grains, avocado and olives, soy foods, and starchy vegetables), animal foods (red meat, processed meat, poultry, eggs, fish and seafood, cheese, cream and butter, and milk and yogurt), refined or processed foods (refined grains, sweets and added sugars, sugary drinks, fruit juice, savory snacks, white potatoes and fries, and mixed dishes) and other foods (added fats and oils; alcohol; coffee, tea and unsweetened drinks; condiments, sauces and seasonings; plant milks; and protein supplements). In the analytic sample ($n = 2,641$), mean energy shares were 24.9% (SD 11.8%) whole plant, 37.2% (SD 12.9%) animal, 24.2% (SD 11.7%) refined or processed, 10.3% (SD 5.9%) other and 3.4% unclassified. Logging-quality tiers (low, medium and high) combined a participant’s number of complete logged days, regularity of multi-item daily logging, and plausibility of mean logged energy relative to sex- and age-specific predicted energy expenditure.

#### Supplementary Methods 3. Reconstruction of 12 primary and 5 supplementary diet scores (Table S2)

Twelve primary dietary pattern indices whose components could be represented from food groups, macronutrients and fiber without dropping components were scored per participant over the ±90-day window (Figure 4): the overall, healthful and unhealthful plant-based diet indices (PDI, hPDI, uPDI); an alternate Mediterranean score (aMED, with plant oils and avocado proxying the MUFA:SFA ratio); the empirical dietary inflammatory and insulinemic indices (EDIP, EDIH); 5 low-carbohydrate scores (overall, animal-based, plant-based, healthy and unhealthy, with plant and animal fat %E proxying unsaturated and saturated fat); and dietary fiber density (g/1,000 kcal). Five additional partial or exploratory indices were evaluated only in supplementary sensitivity analyses (Tables S2, S5–S6, S11; Figures S7–S8) because app logs lacked sodium, trans fat, saturated fat and fatty-acid subfractions: partial DASH (7 of 8 components; sodium unavailable), partial AHEI-2010 (8 of 11 components; trans fat, PUFA and sodium unavailable; long-chain omega-3 proxied by fish grams), partial HEI-2020 (9 of 13 components; 60 of 100 points, omitting saturated fat, fatty-acid ratio, sodium and added sugars, which removes 3 of its 4 moderation penalties), the Planetary Health Diet Index (PHDI, using an added-sugar proxy), and a study-defined non-NOVA ultra-processed energy share. Scores used an independent keyword dictionary matching 93.4% of logged items across 27 component groups and splitting composite dishes equally across matched components. Published scoring rules (cohort quintiles, medians, fixed cutoffs or published weights) were applied (Table S2), and every score was residualized on log median daily energy intake and standardized to mean 0, SD 1 within the cohort before regression (y ~ score + steps + exercise days + covariates, HC3 SEs). To compare variance explained against the primary food-share substitution model (4 non-reference share terms) while accounting for degrees of freedom (Figure 4C; Table S5B), for each outcome we selected the primary diet score with the highest full-sample incremental $R^2$ among the 12 candidates and compared that fixed score against the 4-term food-share model using adjusted $R^2$ and 10 repeats of 10-fold cross-validation across ApoB, fasting insulin, 24-hour CGM mean glucose, hsCRP and HDL-C. In an additional internal sensitivity check repeating score selection inside each training fold (100 folds total), the same score was selected in 100 of 100 folds for ApoB (2.87% vs 4.18% for food shares), 24-hour CGM glucose (5.88% vs 9.17%) and fasting insulin (3.58% vs 3.35%), while training-fold selection yielded 4.54% vs 5.11% for hsCRP (96 of 100 folds selecting Mediterranean) and −0.73% vs −1.26% for HDL-C (negative increments indicate slightly higher held-out prediction error than the covariate-plus-activity baseline; these internal checks retain cohort-derived score definitions and do not test equivalence or external generalization).

#### Supplementary Methods 4. Composite axes and ternary composition maps (Figure S4, Table S15)

The 4 composite axes were calculated as equal-weighted means of standardized biomarkers (log-transformed except raw HbA1c in the Glycemic composite, while individual HbA1c models used log HbA1c): Lipoprotein (log ApoB, log LDL-C), Insulin–triglyceride (log fasting insulin, log triglycerides, inverse log HDL-C; ≥2 required), Glycemic (raw HbA1c, log 24-h CGM mean glucose, log fasting glucose; ≥2 required) and Inflammatory (log hsCRP ≤10 mg/L within ±7 days of the anchor draw, $n = 393$; individual hsCRP models used draws within ±90 days, $n = 426$). Routine secondary markers (LDL-C $n = 586$, HDL-C $n = 584$ and fasting glucose $n = 575$) were matched to the nearest draw within ±7 days of the anchor and were measured in 22% of the analytic sample, so most participants contributed ApoB alone to the Lipoprotein axis, fasting insulin and triglycerides to the Insulin–triglyceride axis, and HbA1c plus 24-h CGM glucose to the Glycemic axis. For ternary composition maps (Supplementary Figure S4), whole plant, animal and refined shares were rescaled to 100% (representing a mean 86% of total logged energy) and partitioned into 64 equilateral triangular cells (12.5% per side). Observed cell colors display covariate-adjusted participant residuals plus the fitted animal and refined terms (shown for cells with $n >= 10$), overlaid with linear main-model contours (Table S15).

#### Supplementary Methods 5. Independent language-model classification audit (Table S13)

From 145,238 distinct food names logged on complete days in the analytic sample, 300 titles were sampled without replacement with probability proportional to total cohort calories. Blinded to rule outputs, a large language model classified each title into the 29 groups using prespecified conventions (composite entrees as mixed dishes; protein powders, shakes and bars as protein supplements; chips, crackers and popcorn as savory snacks). Raw agreement with the regex rules in this calorie-proportional sample was 82.0% across the 29 groups (Cohen $\kappa = 0.81$; 95% bootstrap CI: 0.76, 0.85) and 84.0% across the broad categories ($\kappa = 0.78$; 0.72, 0.83) (Table S13). Item-by-item review of the 54 group-level discrepancies showed 20 boundary-convention differences on composite dishes, 8 unclassified items, and 26 genuine regex misclassifications.

#### Supplementary Methods 6. Cross-dictionary concordance (Table S14)

Per-person energy shares from the first-match 29-group regex rules (Supplementary Methods 1) were compared across all 2,641 participants against component shares from the independent diet-score keyword dictionary (Supplementary Methods 3), which splits composite dishes across ingredients and retains days ≥800 kcal without an upper cap. Participant-level Spearman correlations ranged from $\rho = 0.81$ to 0.84 across the 3 broad categories and from $\rho = 0.48$ to 0.90 across 19 one-to-one food groups (Table S14).

#### Supplementary Methods 7. US population comparison in NHANES 2005–2016 (Figure S2)

Public-use NHANES 2005–2016 adults aged 20 to 79 years without pregnancy, diagnosed diabetes, glucose-lowering therapy or HbA1c ≥6.5% who completed reliable 24-hour dietary recalls (n = 10,425 to 22,120 across outcome-specific survey domains) were mapped from USDA FNDDS food codes into the same 29 groups and 3 categories. Models used biomarker-appropriate survey domains and weights: the fasting subsample for ApoB, LDL-C, triglycerides, fasting insulin and fasting glucose; the examination/recall domain for HDL-C and HbA1c; eligible survey cycles for hsCRP; and the ApoB domain for the US reference intake distribution. Survey-weighted OLS models with Taylor-linearized standard errors regressed each log biomarker on refined, animal and other shares (per 5% of energy; whole plant omitted), age, age squared, sex, race and ethnicity, log energy and survey cycle. To match NHANES recall depth, cohort food shares were recomputed from 2 randomly sampled complete days per participant across 30 replicates using a harmonized specification without wearable activity terms (Supplementary Figure S2B).

#### Supplementary Methods 8. Habitual logging-depth attenuation curves (Figure S1)

Among cohort participants with ≥28 complete logged days ($n = 2{,}650$, including 1,815 in the primary analytic sample), category shares were subsampled at $k = 1, 2, 3, 5, 7, 10, 14, 21$ and 28 random days (10 draws per $k$) and compared against all-day estimates and classical within-to-between-person variance-ratio dilution predictions ($1 / [1 + (\sigma^2_{within} / \sigma^2_{between}) / k]$), with 95% intervals from 1,000 person-level bootstrap resamples (Supplementary Figure S1).

#### Supplementary Methods 9. Mutual adjustment and diet-score ranking stability (Figures S6–S7, Tables S8, S11)

To separate shared lifestyle variance from independent associations, food shares were fitted without wearable activity terms, activity terms without food shares, and both sets together in the primary model (Supplementary Figure S6; Table S8). Attenuation among coefficients significant when fitted alone ($P < 0.05$) was quantified as $100 \times (|\beta_{alone}| - |\beta_{adjusted}|) / |\beta_{alone}|$. Stability of the 17 diet-score rankings (Figure 4) was evaluated by Spearman rank correlation across 5 sensitivity specifications: unresidualized scores, serving-based versus energy-share scoring, ≥28 logged days, high logging tier and low logging tier (Supplementary Figure S7; Table S11).

#### Supplementary Methods 10. Standardized per-SD exposure scaling (Table 2, Figure 4B, Table S16)

To compare food substitutions, named diet scores and physical activity on a single scale, primary per-5%-energy coefficients and confidence limits were multiplied by the analytic-sample SD (in 5%-energy units) of the replacement food category: 12.9% of energy for animal substitutions, 11.7% for refined substitutions and 11.8% for whole-plant substitutions (Table S16). Daily steps and exercise days were scaled by 3,155 steps/d and 2.0 d/wk, respectively, alongside 1 SD of each energy-residualized diet score.

#### Supplementary Methods 11. Individual 29-food-group analyses and potato reclassifications (Figure 2, Figure S3, Tables S4, S22)

Each of the 29 food groups was entered individually (per 5% of energy) alongside total energy, physical activity and primary covariates ($n = 2{,}641$), controlling FDR across the 29 groups per outcome (Table S4). Twelve groups averaging <2% of cohort energy were flagged with open symbols in Figure 2 because a 5%-energy contrast extrapolates beyond typical intake. Group-level within-person post-meal glucose excursions (2-hour incremental area under the CGM curve relative to each user’s mean meal, estimated via DerSimonian–Laird random effects in the companion meal-level study) were compared with habitual between-person biomarker associations via Spearman correlation. Sensitivity models fitted all 29 groups simultaneously (centered against the energy-weighted cohort mean diet) and restricted to the highest logging tier ($n = 632$; Supplementary Figure S3). Moving white potatoes (1.45% of energy; 55% fried) or starchy vegetables (0.57% of energy; sweet potato, corn, peas and winter squash) across categories altered primary food-exchange estimates by at most 0.004 SD per 5% of energy (Table S22).

#### Supplementary Methods 12. Within-person longitudinal repeat laboratory draws (Figure 3B, Table S18)

Across full-cohort participants with consecutive blood draws ≥60 days apart and ≥7 complete logged local calendar days in the window spanning 60 days before through each draw date (timestamps [draw_date − 60 d, draw_date + 1 d) grouped by local calendar date, contrasting with the 04:00 day boundary used in the primary ±90-day exposure; for ApoB, 361 draw pairs in 275 participants; 83 to 360 individuals across outcomes), within-person changes in log biomarkers were regressed on within-person changes in food-category shares (diet-change model) and jointly on food-category shares plus daily steps and exercise days (diet-plus-activity change model), adjusted for changes in log energy intake and inter-draw interval, with person-clustered standard errors (Table S18; hsCRP was excluded from primary concordance because of small repeat-draw sample size). Overall directional concordance (26 of all 30 pairs; 19 of 19 pairs selected by cross-sectional $P < 0.05$, comprising 11 diet and 8 activity pairs, of which 6 also met $P < 0.05$ within person: 5 diet and 1 activity) and magnitude retention were summarized by a descriptive inverse-variance weighted slope through the origin (0.71; parametric CI omitted because cross-sectional estimates are treated as fixed and overlapping contrasts are correlated). Excluding the draw date itself from the 60-day pre-draw window in a sensitivity check yielded an ApoB estimate of +3.16% (95% CI: 0.64%, 5.74%; 347 draw pairs in 262 participants) versus +3.44% (0.98%, 5.97%) for animal in place of whole plant foods.

#### Supplementary Methods 13. Nonlinearity, adiposity, triglyceride adjustment and glycemic components (Figure S5, Tables S19–S21)

Departures from linearity were tested using 4-knot restricted cubic splines (knots at the 5th, 35th, 65th and 95th percentiles) via 2-df HC3 Wald tests in the full analytic sample and high logging tier (Supplementary Figure S5; Table S19). Additional sensitivity models adjusted for body mass index ($n = 1,826$ with recorded BMI, compared against unadjusted models in the identical 1,826 participants; Table S20A), adjusted ApoB models for log triglycerides to evaluate sensitivity of ApoB associations to concurrent triglyceride concentrations (Table S20B), restricted food logs to days strictly before ($n = 1,080$) or on/after ($n = 2,471$; 2,462 strictly after) the anchor blood draw (Supplementary Figure S2C), and disaggregated the Glycemic axis into 24-hour CGM mean glucose, HbA1c and fasting plasma glucose ($n = 575$; Table S21). For the 16 diet–activity interaction tests (Table S9), primary models included no BMI term; the sole FDR-significant interaction (animal in place of whole plant × composite activity on fasting insulin: $b = -0.0151$, $P = 0.0025$, $q = 0.040$, $n = 2,641$) already crossed the FDR threshold upon restricting to the 1,826 participants with recorded BMI before adding BMI ($b = -0.0178$, $P = 0.0032$, $q = 0.052$) and attenuated further with BMI adjustment ($b = -0.0118$, $P = 0.037$, $q = 0.59$).

#### Supplementary Methods 14. AI-assisted logging strata and blood omega-3 validation (Tables S12, S17)

AI-assisted logging (meal photo or natural-language text parsed by large language model) accounted for a median 71.1% (IQR: 30.1%–92.9%) of logged calories. Primary ApoB and fasting insulin substitutions were stratified across logging-quality tiers and tertiles of AI-assisted calorie share ($n$ = 881, 880, 880), testing effect modification via HC3 Wald interaction terms (Supplementary Figure S2C; Tables S12 and S17). As an objective biochemical check in participants with erythrocyte or whole-blood omega-3 index measurements ($n = 91$ in the analytic sample; $n = 103$ overall), Spearman correlations were computed against rule-based and dictionary-based fish intake (Table S17B).

#### Supplementary Methods 15. Two-model LLM item relabeling audit (Table S23)

To verify that results did not depend on regular-expression rules, the 30,413 item titles accounting for 90% of cohort calories were independently labeled by a codebook-prompted language model, and all high-energy disagreements (6,503 titles; 12.5% of total calories) were adjudicated by a second, larger model. Consensus LLM labels reassigned 8.7% of calories across broad categories, lowered unclassified energy from 3.4% to 1.3%, correlated with regex category shares at Spearman $\rho = 0.94$ to 0.97 (including when mixed dishes were reassigned to their primary calorie source), and yielded near-identical biomarker substitution estimates (Table S23).

#### Supplementary Methods 16. Meal-itemization granularity and exercise modalities (Figure 5C, Table S24)

To test whether ingredient-by-ingredient logging versus single-line mixed-dish logging biased substitutions, primary models were further adjusted for mean logged items per day and items per 1,000 kcal, and refined foods were split into mixed dishes versus non-mixed refined foods (Table S24A). Separately, to compare movement modalities (Figure 5C; Table S24B), weekly exercise days were replaced by weekly hours of vigorous cardiovascular exercise, strength training and logged walking (each capped at the 99th percentile) entered simultaneously alongside wearable daily steps and food shares, with all per-SD estimates across full and subset outcomes scaled on the common full analytic-sample SDs (3,155 steps/d, 2.43 h/wk vigorous cardio, 1.81 h/wk strength training and 3.82 h/wk logged walking).

### Supplementary Figures

#### Supplementary Figure S1. Logging depth

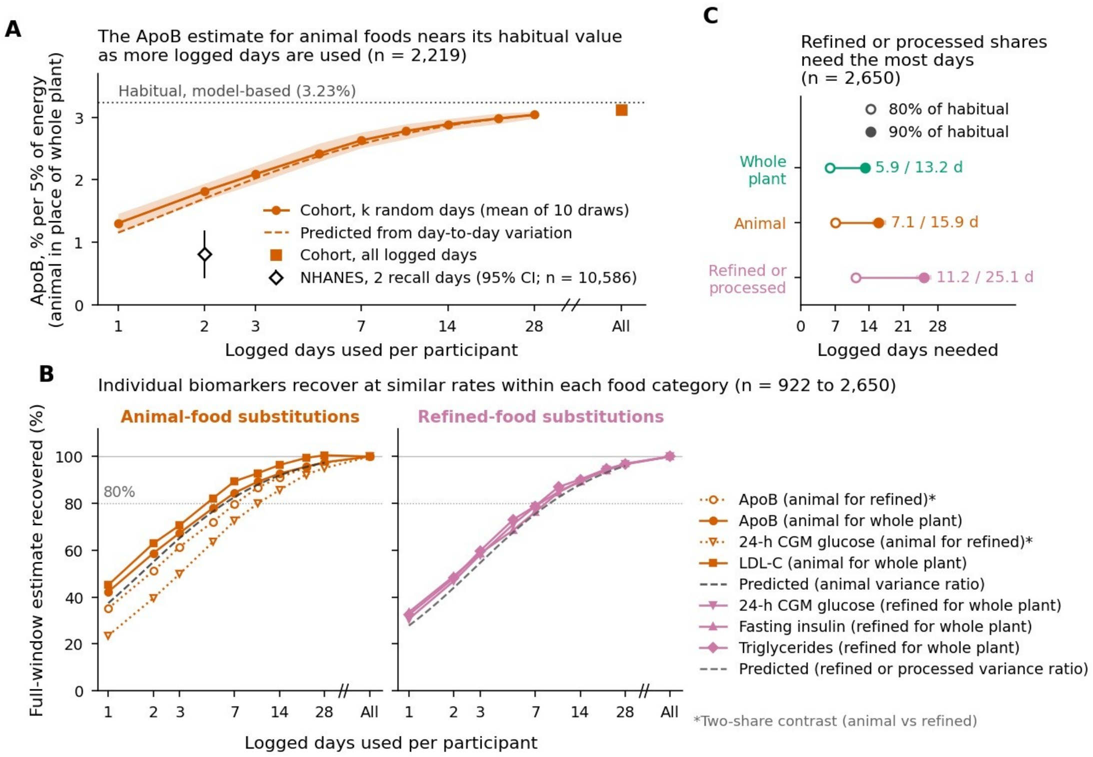


**Supplementary Figure S1. Habitual logging-depth curves across biomarkers.** Participants with ≥28 complete logged days; food shares recomputed from $k$ randomly drawn days (10 replicates per $k$) in models without activity terms. **A**, Apolipoprotein B difference per 5% of energy for animal in place of whole plant foods ($n = 2,219$): empirical subsampled mean (circles; 5th–95th percentile band), variance-ratio dilution prediction (dashed), all logged days (square), habitual asymptote (dotted, 3.23%), and 2-day US adult survey estimate (diamond, 95% confidence interval; $n = 10,586$). **B**, Percentage of the full-window association recovered by $k$ logged days across 7 individual biomarker–substitution pairs ($n$ = 922 to 2,650), grouped into animal-food (left) and refined-food (right) substitutions alongside each category’s single-share variance-ratio prediction (dashed; dotted 80% reference line). **C**, Days required to reach 80% (open) and 90% (filled) of habitual strength with 95% bootstrap intervals ($n = 2,650$).

### Supplementary Figure S2. NHANES comparison and robustness

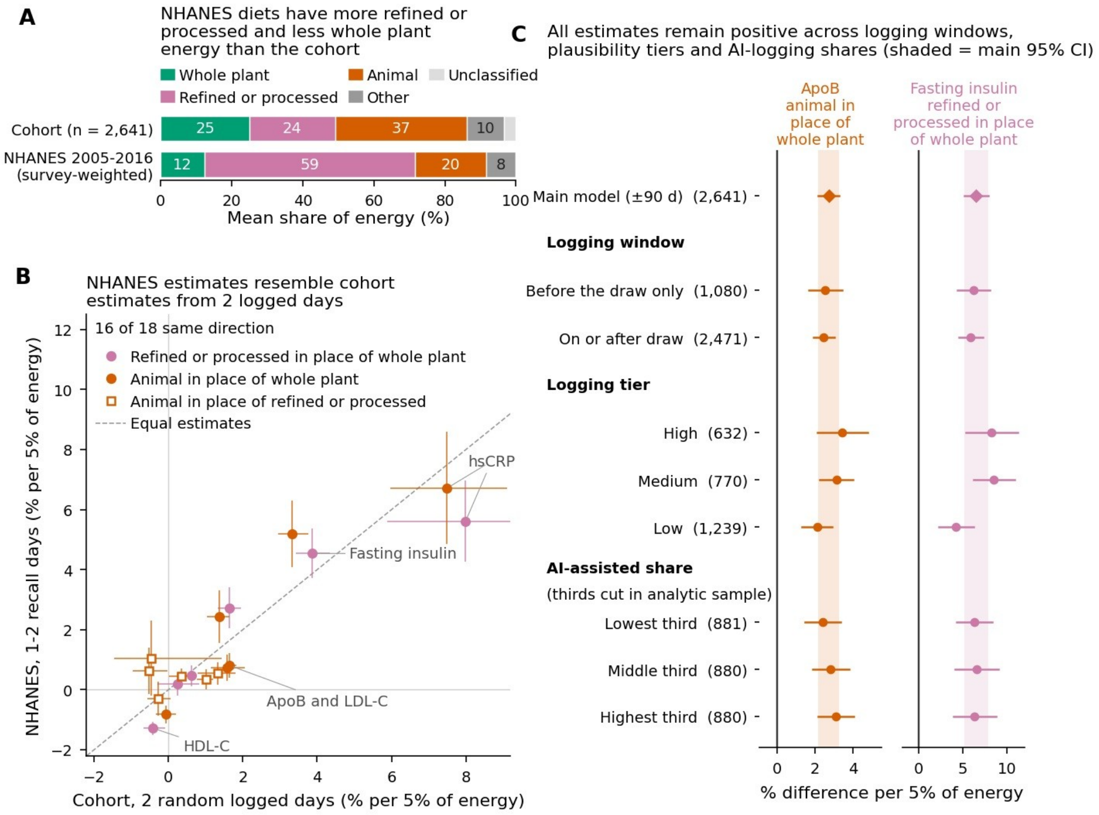



**Supplementary Figure S2. US adult survey comparison (2005–2016) and pre/post-draw and logging-stratum stability.** **A**, Mean food-category shares in the digital cohort (n = 2,641) versus survey-weighted US adults (1–2 recall days). **B**, US adult survey substitution estimates (95% confidence intervals; n = 10,425 to 22,120) plotted against 2-day subsampled cohort estimates (30 draws; n = 683 to 3,875); direction matched in 16 of 18 pairs, including every association statistically significant in the survey. **C**, Primary apolipoprotein B (animal in place of whole plant) and fasting insulin (refined in place of whole plant) estimates using only pre-draw logs (n = 1,080), logs on or after the draw date (n = 2,471), logging-quality tiers, and tertiles of artificial-intelligence–assisted logging relative to zero (solid black reference line) and the primary-model 95% confidence interval (shaded band; Table S17).

### Supplementary Figure S3. Food-map sensitivity analyses

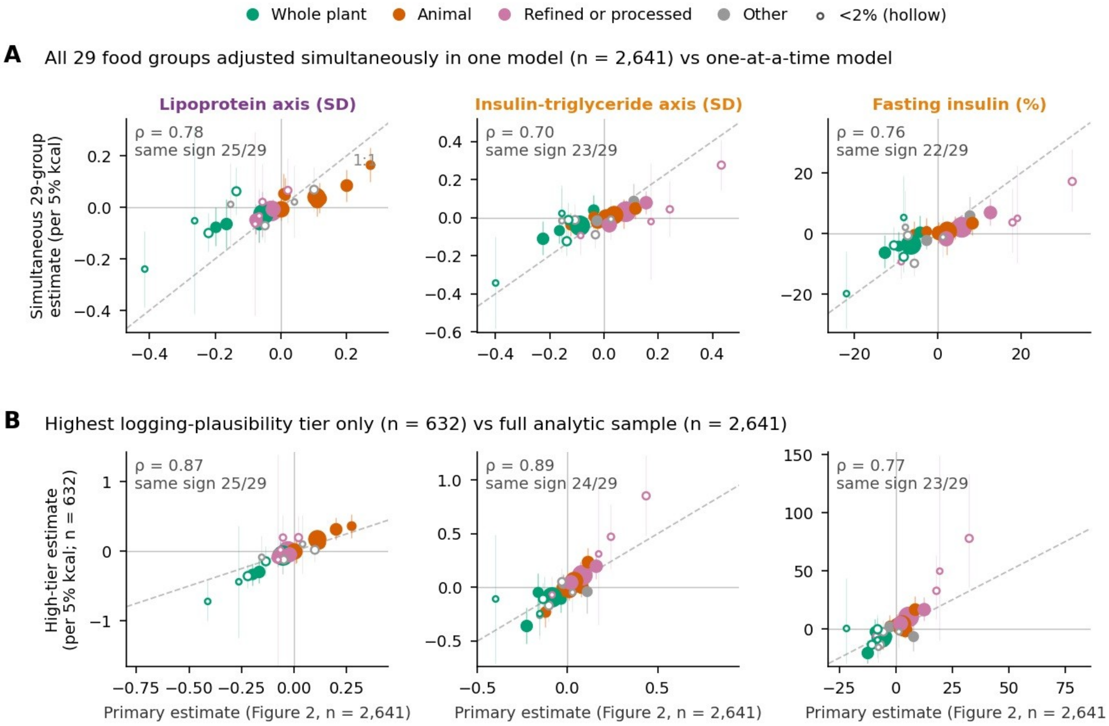


**Supplementary Figure S3. Stability of 29-food-group associations under simultaneous adjustment and in the highest logging tier.** **A**, Simultaneous 29-group model (n = 2,641, y-axis; each group contrasted against the energy-weighted cohort diet) plotted against the primary one-group-at-a-time estimates of Figure 2 (x-axis). **B**, Highest logging-plausibility tier (n = 632, y-axis) plotted against the full analytic sample (n = 2,641, x-axis). Columns show the Lipoprotein axis (SD), Insulin–triglyceride axis (SD) and fasting insulin (%) per 5% of energy (95% confidence intervals; dashed 1:1 line; hollow symbols denote groups <2% of mean energy).

### Supplementary Figure S4. Triangle maps

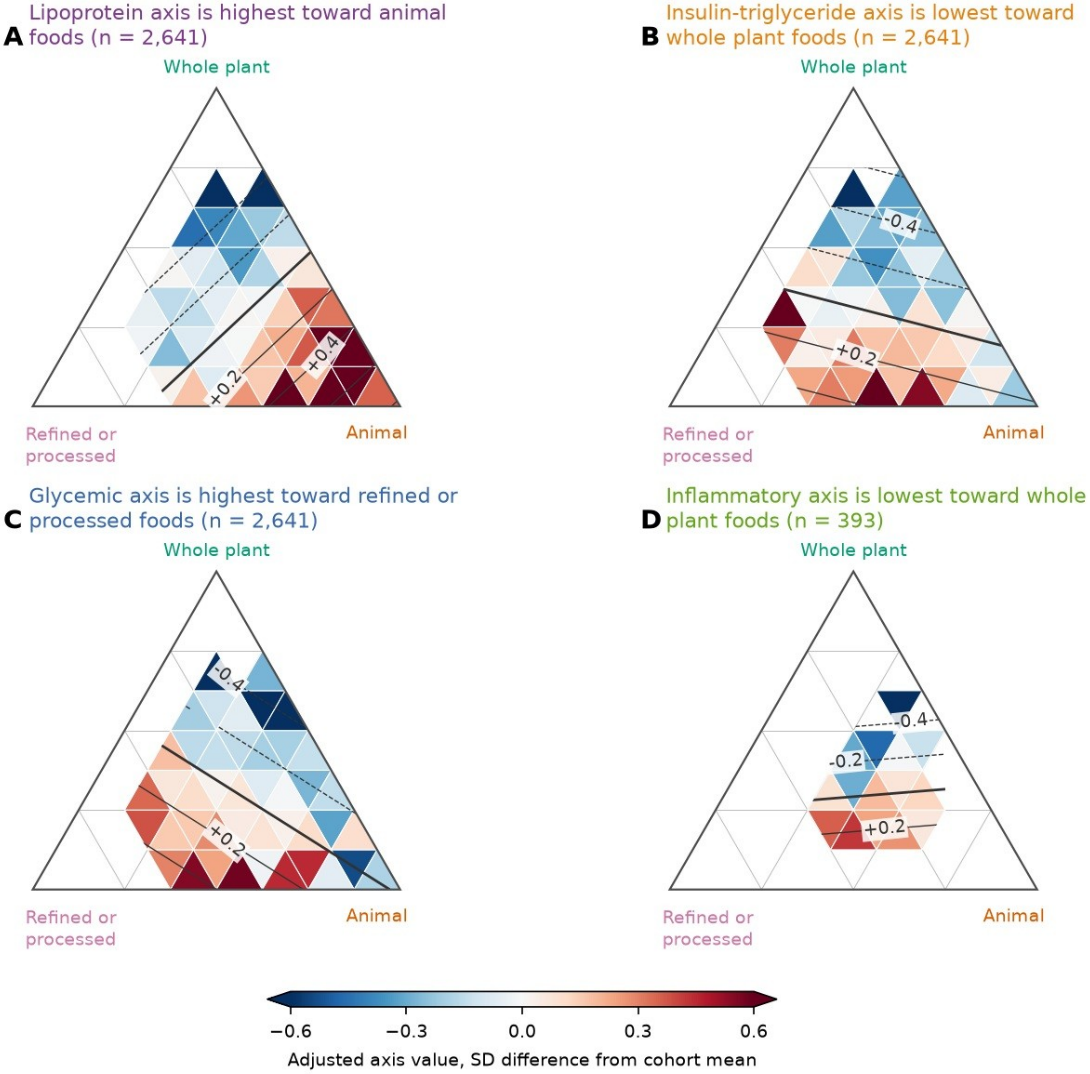


**Supplementary Figure S4. Three-category dietary composition surfaces across the 4 cardiometabolic axes.** Ternary diagrams place participants by rescaled shares of whole plant (top), refined or processed (bottom left) and animal (bottom right) foods across 64 cells (shown for cells with n >= 10). Cell colors show covariate-adjusted observed means (SD difference from cohort mean), overlaid with linear main-model contour lines (Table S15) for the **A** Lipoprotein, **B** Insulin–triglyceride, **C** Glycemic (n = 2,641; 43 cells) and **D** Inflammatory (n = 393; 15 cells) axes.

### Supplementary Figure S5. Shape of the diet–marker associations

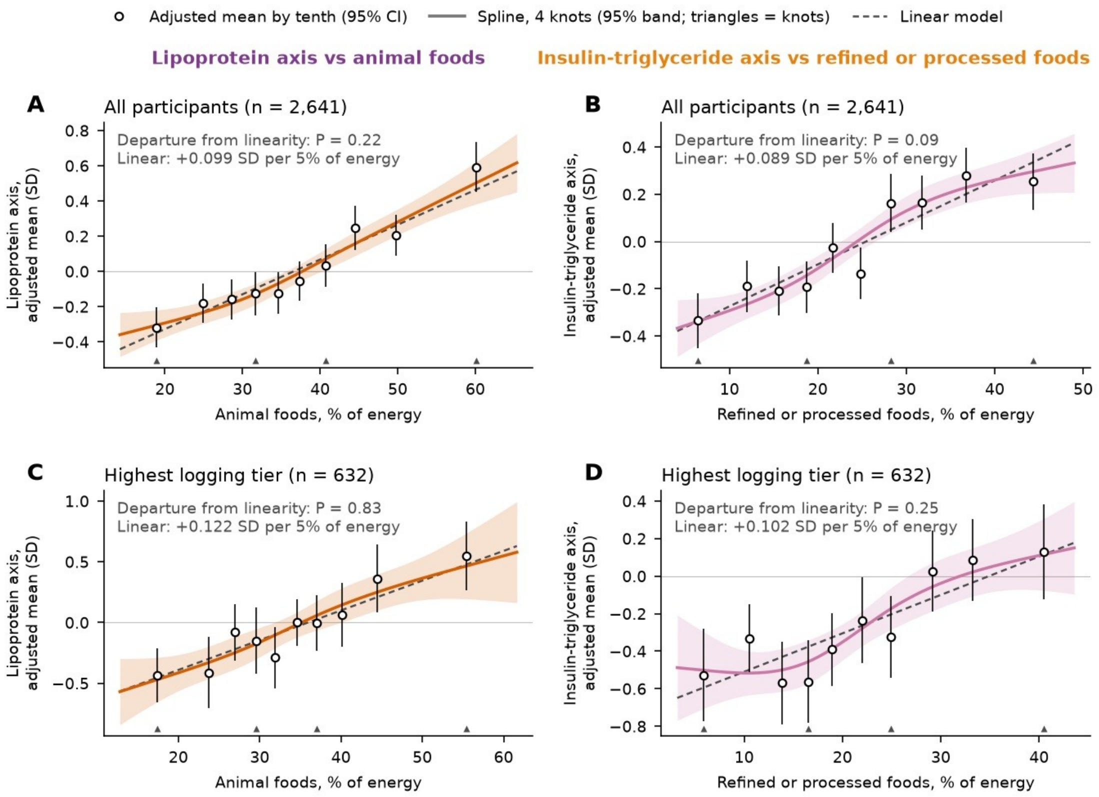


**Supplementary Figure S5. Dose-response linearity across intake tenths.** Covariate-adjusted axis means (95% confidence intervals) across deciles of animal share (Lipoprotein axis) and refined or processed share (Insulin–triglyceride axis), overlaid with 4-knot restricted cubic splines (shaded 95% confidence bands) and linear fits (dashed) at equal total energy relative to whole plant foods in **A–B** the full analytic sample ($n = 2,641$) and **C–D** the highest logging tier ($n = 632$). P values test nonlinear spline terms (Table S19).

### Supplementary Figure S6. Mutual adjustment of diet and activity

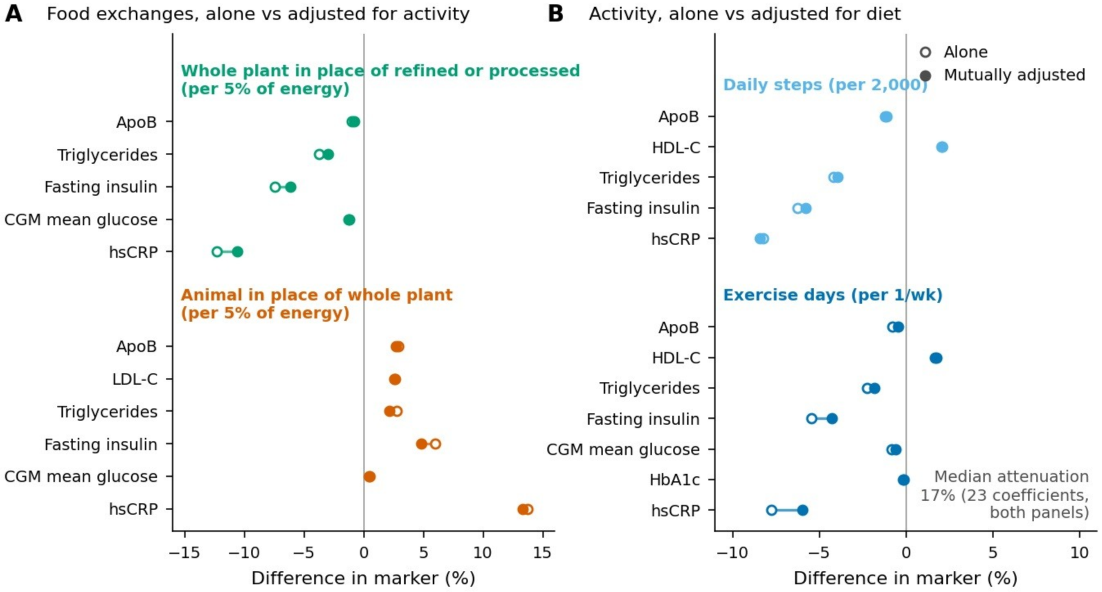



**Supplementary Figure S6. Attenuation of diet and physical activity associations upon mutual adjustment.** Percentage differences across biomarkers for **A** whole plant in place of refined or processed foods (green) and animal in place of whole plant foods (vermilion; per 5% of energy) and **B** daily steps (per 2,000/d) and exercise days (per 1 d/wk) when fitted alone (open circles) versus mutually adjusted in the primary model (filled circles) among the 23 terms with $P < 0.05$ alone (median attenuation, 17%; exercise days with apolipoprotein B attenuated by 43%; Table S8).

### Supplementary Figure S7. Ranking robustness of diet scores

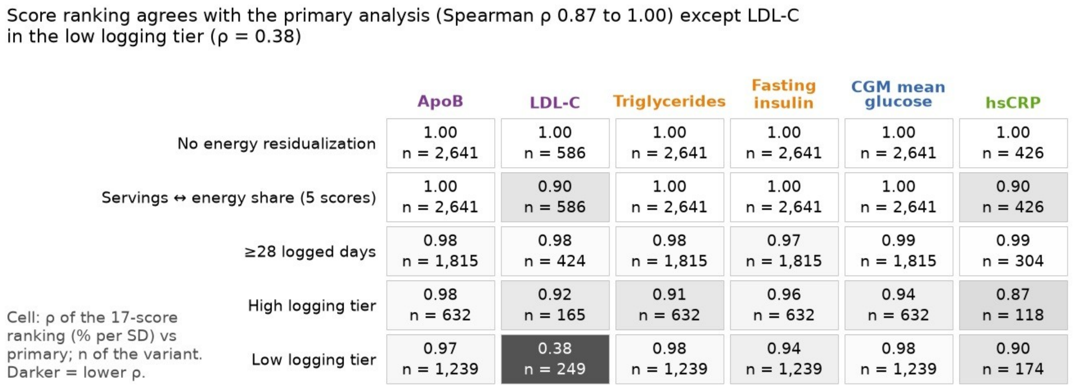

Score ranking agrees with the primary analysis (Spearman $\rho$ 0.87 to 1.00) except LDL-C in the low logging tier ($\rho = 0.38$)

| | ApoB | LDL-C | Triglycerides | Fasting insulin | CGM mean glucose | hsCRP |
|---|---|---|---|---|---|---|
| No energy residualization | 1.00<br>n = 2,641 | 1.00<br>n = 586 | 1.00<br>n = 2,641 | 1.00<br>n = 2,641 | 1.00<br>n = 2,641 | 1.00<br>n = 426 |
| Servings ↔ energy share (5 scores) | 1.00<br>n = 2,641 | 0.90<br>n = 586 | 1.00<br>n = 2,641 | 1.00<br>n = 2,641 | 1.00<br>n = 2,641 | 0.90<br>n = 426 |
| ≥28 logged days | 0.98<br>n = 1,815 | 0.98<br>n = 424 | 0.98<br>n = 1,815 | 0.97<br>n = 1,815 | 0.99<br>n = 1,815 | 0.99<br>n = 304 |
| High logging tier | 0.98<br>n = 632 | 0.92<br>n = 165 | 0.91<br>n = 632 | 0.96<br>n = 632 | 0.94<br>n = 632 | 0.87<br>n = 118 |
| Low logging tier | 0.97<br>n = 1,239 | 0.38<br>n = 249 | 0.98<br>n = 1,239 | 0.94<br>n = 1,239 | 0.98<br>n = 1,239 | 0.90<br>n = 174 |

Cell: $\rho$ of the 17-score ranking (% per SD) vs primary; n of the variant. Darker = lower $\rho$.

**Supplementary Figure S7. Rank-order stability of all 17 diet scores (12 primary plus 5 supplementary partial/exploratory indices) across construction and sample variants.** Cells display Spearman rank correlations ($\rho$) between per-SD biomarker associations in the primary specification ($n = 2,641$; LDL cholesterol $n = 586$; high-sensitivity C-reactive protein $n = 426$) and 5 sensitivity variants: unresidualized scores, serving-based scoring (5 applicable indices), participants with ≥28 logged days, high logging tier and low logging tier (Table S11).

### Supplementary Figure S8. Diet maps with the Glycemic and Inflammatory axes

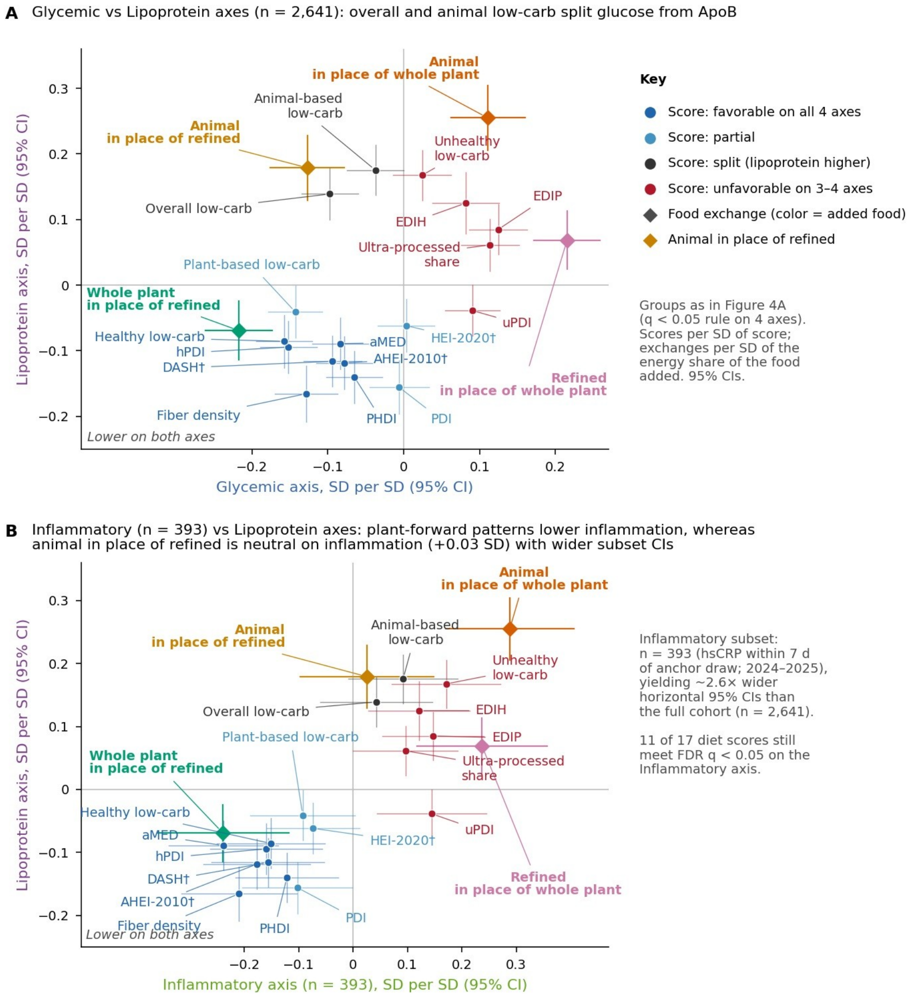


**Supplementary Figure S8. All 17 named dietary patterns (12 primary plus 5 supplementary partial or exploratory indices) and food substitutions on the Glycemic and Inflammatory versus Lipoprotein axes.** Per-SD associations (95% confidence intervals) of all 17 diet scores (circles, colored by multi-axis groupings) and equal-energy food exchanges (diamonds) plotted on **A** the Glycemic axis ($x$, $n = 2{,}641$) versus Lipoprotein axis ($y$, $n = 2{,}641$) and **B** the Inflammatory axis ($x$, $n = 393$) versus Lipoprotein axis ($y$, $n = 2{,}641$), adjusted as in Figure 4B. Panel B illustrates that plant-forward patterns strongly lower inflammatory burden (11 of 17 scores met $q < 0.05$ on the Inflammatory axis: 7 favorable and 4 unfavorable), whereas animal-for-refined substitutions are neutral on inflammation (+0.03 SD) with ~2.6× wider horizontal confidence intervals due to smaller subset size. †Partial reconstructions (DASH 7/8, AHEI-2010 8/11, HEI-2020 9/13 omitting 40 of 100 moderation points including saturated fat and added sugars); PHDI and the non-NOVA ultra-processed proxy are also supplementary-only sensitivity indices (Table S2).

### Directory of Supplementary Tables (Provided in Companion CSV Archive)

All 24 supplementary tables are provided in full as UTF-8 CSV files in the companion Supplementary Tables archive (`Table_S00_Index.csv` plus `Table_S01.csv` through `Table_S24B.csv`).

| Table | Part | Title and Analytic Scope |
| --- | --- | --- |
| **Table S1** | Part II | Ordered 38 regular-expression food-group classification rules and category mappings |
| **Table S2** | Part II | Construction, component coverage, cohort cutoffs and scoring directions for the 12 primary and 5 supplementary partial/exploratory diet indices |
| **Table S3** | Part I | Primary equal-energy food exchanges (per 5% kcal) and physical activity across 8 biomarkers and 4 axes ($n = 2,641$) |
| **Table S4** | Part I | Individual associations across all 29 food groups (per 5% kcal) and post-meal CGM excursions ($n = 2,641$) |
| **Table S5** | Part I | Associations of all 17 standardized diet scores (12 primary plus 5 supplementary partial/exploratory; per 1 SD) across 8 biomarkers and 4 axes ($n = 2,641$) |
| **Table S6** | Part I | Ranking of all 17 diet scores (12 primary plus 5 supplementary partial/exploratory) by favorable/unfavorable axes ($q < 0.05$) and net SD sum |
| **Table S7** | Part I | Unique diet, unique physical activity and shared incremental variance explained ($R^2$, %) across outcomes |
| **Table S8** | Part I | Diet and physical activity coefficients (95% CIs) estimated alone versus mutually adjusted |
| **Table S9** | Part I | Diet-share by composite physical activity interaction tests (16 product terms, FDR-adjusted) |
| **Table S10** | Part I | Spearman correlations between wearable daily steps, exercise frequency and food-category energy shares |
| **Table S11** | Part II | Spearman rank correlations of per-SD diet-score associations across construction and logging-tier variants |
| **Table S12** | Part II | Median food-category shares across logging-quality tiers and tertiles of AI-assisted calorie logging |
| **Table S13** | Part II | Blinded language-model audit versus regex food-group and category assignments (300 calorie-weighted items) |
| **Table S14** | Part II | Participant-level concordance between 29-group regex shares and component-splitting diet-score dictionary shares |
| **Table S15** | Part I | Ternary composition maps: agreement between observed covariate-adjusted cell means and linear model predictions |
| **Table S16** | Part I | Food substitutions and physical activity expressed on a common per-1-SD exposure scale (Table 2 source) |
| **Table S17** | Part II | Estimates stratified by logging tier and AI-logging tertiles (S17A, C) and blood omega-3 index correlations (S17B) |
| **Table S18** | Part I | Longitudinal within-person biomarker changes across repeat blood draws ≥60 days apart versus cross-sectional estimates |
| **Table S19** | Part I | Restricted cubic spline (4-knot) Wald and F tests for departure from linearity in full and high-tier samples |
| **Table S20** | Part I | Sensitivity of primary estimates to BMI adjustment ($n = 1,826$; S20A) and triglyceride-adjusted ApoB (S20B) |
| **Table S21** | Part I | Disaggregated Glycemic axis components (24-h CGM glucose, HbA1c, fasting glucose) across exchanges and low-carb scores |

| Table | Part | Title and Analytic Scope |
|---|---|---|
| **Table S22** | Part II | Sensitivity of food-exchange axis estimates to reclassifying white potatoes and starchy vegetables across categories |
| **Table S23** | Part II | Food-exchange estimates under two-model consensus LLM item relabeling (30,413 titles) and mixed-dish reassignment |
| **Table S24** | Part I & II | Sensitivity to meal-itemization granularity (S24A) and jointly modeled exercise modalities (S24B: vigorous cardio, strength, walking) |
