## Supplementary material for "Multiweek digital food logging and wearable activity resolve diet and exercise trade-offs across glucose, insulin, inflammation, and apolipoprotein B": STROBE-nut Checklist

### STROBE-nut checklist (v10.3, submission-ready)

Items from Lachat C, et al. STROBE-nut: an extension of the STROBE statement. PLoS Med 2016;13(6):e1002036, doi:10.1371/journal.pmed.1002036 (Table 1; CC BY 4.0). Item wording below is paraphrased.

“Where covered” refers to the v10.3 medRxiv Manuscript and Supplementary Material.

Status counts: COVERED 51, PARTLY COVERED 2, NOT APPLICABLE 5

| Item | Section | Item (paraphrased) | Where covered | Status | Notes |
|---|---|---|---|---|---|
| 1a | Title and abstract | Study design named with a common term in title or abstract | Abstract: Methods ("estimated cross-sectional differences across 8 biomarkers..."); Methods: Study population ("We conducted a cross-sectional analysis...") | COVERED | Named explicitly in Abstract and Methods. |
| nut-1 | Title and abstract | Dietary assessment method stated in title, abstract or keywords | Title ("Multiweek digital food logging"); Abstract ("Multiweek AI-assisted food logs"); Keywords ("food logging") | COVERED | |
| 1b | Title and abstract | Informative, balanced abstract | Abstract (structured: Background, Objective, Methods, Results, Conclusions; <=300 words including headings) | COVERED | Structured abstract <=300 words. |
| 2 | Introduction | Scientific background and rationale | Introduction (paragraphs 1-2) | COVERED | |
| 3 | Introduction | Specific objectives and prespecified hypotheses | Introduction (paragraph 3); Methods: Study population & Statistical analysis (cross-sectional observational analysis; 5 questions stated in Introduction) | COVERED | |
| 4 | Methods | Key elements of study design early | Methods: Study population ("We conducted a cross-sectional analysis...") | COVERED | |
| 5 | Methods | Setting, locations, relevant dates | Methods: Study population (adult US members, decentralized protocol LH-001, anchor draws 2023-2025, +/-90-day window) | COVERED | |
| nut-5 | Methods | Setting characteristics that might affect intake | Methods: Study population (consumer metabolic health program with real-time CGM and app feedback); Discussion (paragraph 5: health-engaged program members and AI-assisted logging) | COVERED | |
| 6a | Methods | Eligibility criteria and selection (cross-sectional) | Methods: Study population; Figure 1A | COVERED | |
| nut-6 | Methods | Dietary, physiological or nutritional characteristics used in selection | Methods: Study population & Food logging (no diabetes-range HbA1c >=6.5% or fasting glucose >=126 mg/dL; screening >=14 calendar days >=800 kcal and >=14 positive step days; exposure 04:00 days 800-6,000 kcal, items <3,000 kcal, 500-50,000 steps; n = 2,638 strict check in Supplement) | COVERED | |
| 6b | Methods | Matching criteria | - | NOT APPLICABLE | No matching. |
| 7 | Methods | Outcomes, exposures, confounders, effect modifiers defined | Methods: Food logging and classification; Physical activity and outcomes; Statistical analysis; Supplementary Methods 1-16 | COVERED | |
| nut-7.1 | Methods | Foods, food groups, nutrients defined | Methods: Food logging and classification; Supplementary Methods 1-2; Table S1 | COVERED | |

| Item | Section | Item (paraphrased) | Where covered | Status | Notes |
| --- | --- | --- | --- | --- | --- |
| nut-7.2 | Methods | Dietary patterns or indices: methods and nutritional properties | Methods: Food logging and classification; Supplementary Methods 3; Table S2 | COVERED | All 12 primary standardized reconstructed diet scores plus 5 supplementary partial/exploratory indices, sources, component definitions and deviations documented in Table S2. |
| 8 | Methods | Sources and measurement of each variable | Methods: Food logging and classification; Physical activity and outcomes | COVERED | |
| nut-8.1 | Methods | Dietary assessment method in detail (portion size, days, items, administration, quality assurance, supplements) | Methods: Food logging and classification (free-text/photo with LLM item, portion and nutrient estimation; database/barcode; median 39 days; logging-quality tiers; noncaloric supplements excluded; protein supplements in Other); Table S24A (items/day and items/1,000 kcal) | COVERED | |
| nut-8.2 | Methods | Food composition data and matching procedure | Methods: Food logging and classification (Nutritionix and Passio food composition databases; OpenAI LLM for AI-assisted entries; ordered regex rules in Table S1 and component dictionary in Supplementary Methods 3 and 6) | COVERED | |
| nut-8.3 | Methods | Comparison with dietary reference values | - | NOT APPLICABLE | No comparison with dietary reference values. |
| nut-8.4 | Methods | Nutritional biomarkers (STROBE-ME) | Results; Supplementary Methods 14; Table S17B (blood omega-3 index credibility check vs logged fish, $n = 91$ and $n = 103$) | COVERED | Used strictly as an internal credibility check, not a study outcome. |
| nut-8.5 | Methods | Assessment of nondietary data and timing relative to diet | Methods: Physical activity and outcomes (+/-90-day logging/activity window around anchor lab draw; routine laboratory markers matched to nearest available measurement within +/-7 days; standalone hsCRP within +/-90 days and Inflammatory axis within +/-7 days) | COVERED | |
| nut-8.6 | Methods | Validity of the dietary assessment; internal or external validation | Results; Figure 1D; Supplementary Figure S1; Supplementary Methods 5-6, 8, 14-16; Tables S12-S14, S17, S23, S24A | COVERED | Explicitly distinguishes internal consistency/relabeling checks from external validation against weighed records or dietitian coding. |
| 9 | Methods | Efforts to address bias | Methods: Statistical analysis; Results (robustness checks); Supplementary Methods 12-16 | COVERED | |
| nut-9 | Methods | Bias in dietary assessment (misreporting, reactivity, imputation) | Methods: Food logging (800-6,000 kcal complete days, logging-quality tiers); Results (pre-draw vs post-draw windows, AI-share thirds, logging granularity); Discussion (Limitations) | COVERED | |
| 10 | Methods | How study size was arrived at | Methods: Study population ("All eligible participants were analyzed without an a priori sample-size calculation.") | COVERED | |
| 11 | Methods | Handling of quantitative variables and groupings | Methods: Statistical analysis (per 5% of energy, per 2,000 steps/d, per 1 exercise day/wk, common per-SD scale); Supplementary Methods 10 and 13 | COVERED | |
| nut-11 | Methods | Categorization of dietary data, nonconsumers, reference category | Methods: Food logging and classification ("continuous shares of logged energy over all complete logging days, with nonconsumers retained at 0%"); Statistical analysis (whole plant as reference) | COVERED | |
| 12a | Methods | All statistical methods incl. confounding control | Methods: Statistical analysis; Supplementary Methods 4-16 | COVERED | |

| Item | Section | Item (paraphrased) | Where covered | Status | Notes |
| --- | --- | --- | --- | --- | --- |
| 12b | Methods | Subgroups and interactions | Methods: Statistical analysis; Supplementary Methods 14; Tables S9, S17 | COVERED | |
| 12c | Methods | Missing data | Methods: Study population (complete-case analysis); Physical activity and outcomes (marker subset sample sizes); Table 1 | COVERED | |
| 12d | Methods | Cross-sectional: sampling strategy | - | NOT APPLICABLE | Convenience digital health cohort; NHANES comparator uses survey weights (Supplementary Methods 7). |
| 12e | Methods | Sensitivity analyses | Methods: Statistical analysis; Results; Supplementary Methods 9, 11-16; Figures S2-S8; Tables S17-S24 | COVERED | |
| nut-12.1 | Methods | Methods to combine dietary data | Methods: Food logging and classification; Supplementary Methods 2-3, 6 | COVERED | |
| nut-12.2 | Methods | Energy adjustment, intake modeling, weighting | Methods: Statistical analysis (substitution model at equal energy controlling log energy); Food logging and classification (diet scores residualized on log energy) | COVERED | |
| nut-12.3 | Methods | Adjustment for measurement error | Primary models fit observed multiweek intakes without measurement-error correction; descriptive regression-dilution curves in Figure 1D and Supplementary Methods 8 | COVERED | |
| 13a | Results | Numbers at each stage | Methods: Study population; Results (first section); Figure 1A (3,970 -> 661 and 668 excluded -> 2,641) | COVERED | |
| 13b | Results | Reasons for nonparticipation | Figure 1A (<14 days of step data; missing ApoB, fasting insulin or triglycerides) | COVERED | |
| 13c | Results | Flow diagram | Figure 1A | COVERED | |
| nut-13 | Results | Number excluded for missing, incomplete or implausible dietary data | Methods: Study population (3,970 met screening >=14 calendar days >=800 kcal; exposure 800-6,000 kcal checked in n = 2,638); Table S12 (tiers) | PARTLY COVERED | Pre-3,970 enrollment counts prior to the >=14 complete-day filter are upstream of the study cohort frame. |
| 14a | Results | Participant characteristics, exposures, confounders | Results (first section); Table 1 | COVERED | |
| 14b | Results | Number with missing data per variable | Table 1 (bracketed n for BMI, steps, exercise days, ApoB, LDL-C, HDL-C, triglycerides, insulin, hsCRP) | COVERED | |
| 14c | Results | Follow-up time (cohort) | - | NOT APPLICABLE | Cross-sectional primary design; repeat-draw intervals summarized in Supplementary Methods 12 and source CSV. |
| nut-14 | Results | Characteristics across exposure categories; total population vs consumers | Table 1; Figure 1B-C; Figure 5A (food shares across activity tenths); Table S12 (shares across logging tiers and AI thirds) | COVERED | Continuous energy shares include nonconsumers at 0%. |
| 15 | Results | Outcome summary measures | Table 1 | COVERED | |
| 16a | Results | Unadjusted and adjusted estimates with precision; confounders | Table 2; Figures 2-5; Figure S6 (diet/activity alone vs mutually adjusted); Tables S3-S11, S16-S24 | PARTLY COVERED | Equal-energy substitution requires energy adjustment by construction; diet-alone vs activity-adjusted estimates are shown in Figure S6 and Table S8, and BMI/TG-adjusted models in Table S20. |
| 16b | Results | Category boundaries | Figure 1C; Figure 5A; Figure S5 (tenth medians and spline knots); Table S12 | COVERED | |

| Item | Section | Item (paraphrased) | Where covered | Status | Notes |
| --- | --- | --- | --- | --- | --- |
| 16c | Results | Absolute risk | - | NOT APPLICABLE | Continuous cardiometabolic biomarkers. |
| nut-16 | Results | Nutrient intakes with or without supplements | Methods: Food logging and classification (noncaloric vitamin/mineral supplements excluded from energy shares; protein supplements in Other); Table 1 | COVERED | |
| 17 | Results | Other analyses (subgroups, interactions, sensitivity) | Results; Figures 2-5; Supplementary Figures S1-S8; Supplementary Tables S3-S24 | COVERED | |
| nut-17 | Results | Sensitivity analyses incl. exclusion of misreporters | Results; Figures S2C, S3B, S5C-D, S7; Tables S17, S19, S20, S22-S24 | COVERED | |
| 18 | Discussion | Key results | Discussion (paragraph 1) | COVERED | |
| 19 | Discussion | Limitations, direction and magnitude of bias | Discussion (paragraphs 4 and 5) | COVERED | |
| nut-19 | Discussion | Limitations of dietary data sources and methods | Discussion (paragraph 5: self-selected cohort, unvalidated AI photo and text estimates that underreport total calories, subset biomarker sample sizes, fat-share proxies and relegation of partial DASH/AHEI-2010/HEI-2020 reconstructions to supplementary sensitivity tables) | COVERED | |
| 20 | Discussion | Cautious overall interpretation | Discussion (paragraphs 2-6: explicit observational framing alongside within-person longitudinal checks and trial context) | COVERED | |
| nut-20 | Discussion | Nutritional relevance of findings | Discussion (paragraphs 2 and 3) | COVERED | |
| 21 | Discussion | Generalizability | Discussion (paragraph 5; Figure S2 comparison with NHANES) | COVERED | |
| 22 | Other information | Funding and role of funders | Funding; Conflict of interest | COVERED | |
| nut-22.1 | Other information | Consent and ethics approval | Methods: Study population (protocol LH-001, Advarra IRB Pro00058897, electronic informed consent with HIPAA authorization) | COVERED | |
| nut-22.2 | Other information | Data collection tools and data access | Data sharing (participant data restricted under LH-001; aggregate CSV tables provided; analysis and figure code plus aggregate source-data tables publicly available under an MIT license at https://github.com/PrecisionLongevity/levels-diet-activity-paper-code, release v1.0, commit 29d655d); Declaration of generative AI use | COVERED | |
